# Open-weight language models for patient-level identification of neurological diseases from clinical notes across a multi-hospital data warehouse: a development, validation and population-scale study

**DOI:** 10.64898/2026.12.03.26369365

**Authors:** Louis Corneloup, Camille Koczorowski, Lea Aguilhon, Clemence Sarrau, Octave Guinebretiere, Quentin Calonge, Thomas Nedelec

**Author notes:** Co-last author (Quentin Calonge, Thomas Nedelec).

## Abstract

**Background:** Cohorts derived from clinical data warehouses rely largely on diagnostic codes, whereas much diagnostic evidence exists only in free-text notes. We assessed whether open-weight large language models (LLMs), deployed within hospital infrastructure, could adjudicate patient-level neurological diagnoses from longitudinal notes and identify patients whose notes support a target diagnosis despite the absence of a corresponding diagnostic code.

**Methods:** Our pipeline retrieves disease-specific passages, removes duplicated text and assembles a chronological dossier, from which an LLM assigns a diagnosis and a separate label of documentary certainty. In the Assistance Publique–Hôpitaux de Paris data warehouse, we identified patients with amyotrophic lateral sclerosis (ALS) or other motor neuron diseases, multiple sclerosis, parkinsonian syndromes, and Huntington disease or other choreas, by ICD-10 code or by keyword alone. After development over three annotation rounds, the last on a sample of 800 patient–task observations, we evaluated seven local configurations on 800 independent validation observations annotated by a clinician. We then applied the configuration retained after development to candidates who met the final selection criteria.

**Findings:** Initial selection identified 143,900 distinct candidate patients. Of the 800 validation observations, 738 yielded a dossier adjudicated by the LLMs. Across all 800 observations, the diagnostic accuracy of the pipeline against the reader was 89.8–95.0% overall, 96.0–97.1% on the observations labelled clear and 55.8–75.0% on the others, depending on the model configuration; agreement on documentary certainty was lower (κ 0.391–0.587 across configurations, versus 0.816–0.909 for the diagnosis). Against the reader’s clear target diagnoses, those of Gemma 4 31B had a positive predictive value of 97.7–100.0% and a sensitivity of 87.4–100.0% in the four ICD-10 groups, and of 95.0–100.0% and 75.0–100.0% in the keyword-only groups, which held 4–20 such diagnoses each. In the population-scale analysis, Gemma 4 31B assigned a clear diagnosis of ALS to 4,696 patients, of multiple sclerosis to 19,415, of Parkinson disease or an atypical parkinsonian syndrome to 32,180 and of Huntington disease to 1,187; 15.5%, 27.3%, 43.2% and 46.4% of them, respectively, had no corresponding ICD-10 code.

**Interpretation:** Locally deployed open-weight LLMs achieved high diagnostic agreement with a clinician on held-out neurological records, with lower agreement on documentary certainty. At population scale, a substantial share of clear diagnoses concerned patients without the corresponding diagnostic code.

## Introduction

Clinical data warehouses hold the records of entire hospital populations, offering the prospect of assembling disease cohorts at a scale that would otherwise be difficult to achieve. These records are generated for care, administration and reimbursement, rather than for a predefined research question. Their reuse therefore requires attention to how patients enter the dataset, which information is recorded, and what that information can establish. For cohort construction, a central task is to determine whether the available clinical record supports a patient’s inclusion under an explicit disease definition [1].

Much of the information needed for this task remains in free-text notes: symptoms, diagnostic assessments, treatments and the reasoning that connects them. Extracting this information into a computable form has long been a central objective of clinical natural language processing (NLP). Systems combining dictionaries, rules and trained statistical models have made clinical narratives accessible to research beyond the information captured by administrative codes [2].

More recently, large language models (LLMs) have opened a more flexible route to clinical information extraction. A task can be specified through natural-language instructions covering the clinical scope, definitions and expected outputs, and a pretrained model can follow them without task-specific training, reducing the need for a task-specific labelled training corpus [3]. Clinical studies have built on these capabilities. One open-source pipeline extracts structured information from oncology reports within local hospital infrastructure [4]. In obstetrics, clinical concepts extracted by an LLM from discharge summaries were combined with explicit rules to identify postpartum haemorrhage, a phenotype anchored to a single admission [5]. This extract-then-phenotype approach separates the identification of evidence from the decision about what that evidence establishes.

For neurological diseases, information extraction is not phenotyping. A diagnosis may emerge through years of competing assessments, and a disease mention may describe a working hypothesis, a diagnosis subsequently ruled out, or an affected relative whose history motivates the patient’s investigation. Distinguishing the patient from other people mentioned in the record, and established disease from hypothetical or historical statements, is a longstanding clinical NLP problem [6]. The boundaries between neighbouring conditions are not always sharp: Parkinson disease and other parkinsonian syndromes, amyotrophic lateral sclerosis (ALS) and primary lateral sclerosis, or multiple sclerosis and an isolated demyelinating episode. Across successive notes, the further challenge is to reconcile statements made at different times: an early Parkinson diagnosis may later be reinterpreted as drug-induced parkinsonism, while the original label persists in copied histories. Even correctly extracted mentions therefore do not establish cohort membership. What is required is adjudication at the patient level: weighing the documented evidence, resolving contradictions in their temporal context, and deciding which diagnosis the clinical history supports.

Records also differ in how well they support a conclusion: some contain repeated specialist assessments, others isolated mentions or unresolved investigations. This variation need not be random: electronic record completeness is associated with health status, with more complete records disproportionately representing sicker patients [7]. An absence of supporting documentation cannot therefore be interpreted as an absence of disease. A diagnostic assignment should be accompanied by an indication of whether the available documentation supports a clear conclusion. Assigning a diagnosis and recognising when the record remains difficult to interpret are related but distinct tasks.

We present NeuroCohort Builder (ncob), a software pipeline for patient-level neurological phenotyping from free-text clinical notes using locally deployed, open-weight LLMs (Figure 1). Disease-specific patterns retrieve candidate passages, which are deduplicated and assembled chronologically into a patient dossier. The model then assigns a diagnostic category and a label of documentary certainty, which states whether the record reaches a clear conclusion and, if not, why. This label allows a cohort to be restricted to clearly documented cases, or manual review to be directed to the others. We designed ncob to be run for clinical research, inside a hospital data warehouse, and this sets three constraints. Clinical notes cannot leave the hospital, so the models run locally [4]. Computing resources are limited: inference runs on a single A100 GPU, with off-the-shelf models used without fine-tuning. Finally, it must scale to a whole candidate population, here 143,900 patients. The same pipeline and task-description format serve the four disease groups studied here.

We evaluated ncob in the Assistance Publique–Hôpitaux de Paris clinical data warehouse, for ALS and other motor neuron diseases, multiple sclerosis, Parkinson disease and other parkinsonian syndromes, and Huntington disease and other choreas. We first assessed whether seven open-weight model configurations agree with a clinician on the diagnosis and on its documentary certainty, on 800 annotated observations independent of those used for development. We also measured throughput, and separated the model’s adjudication of retrieved excerpts from the performance of the complete pipeline, which includes retrieval and the patients for whom no usable excerpt is found. We then applied the configuration retained after development to the candidates retained for population-scale analysis, to find and count the patients whose diagnosis is clearly documented in the notes but who carry no corresponding diagnostic code.

**Figure 1.**
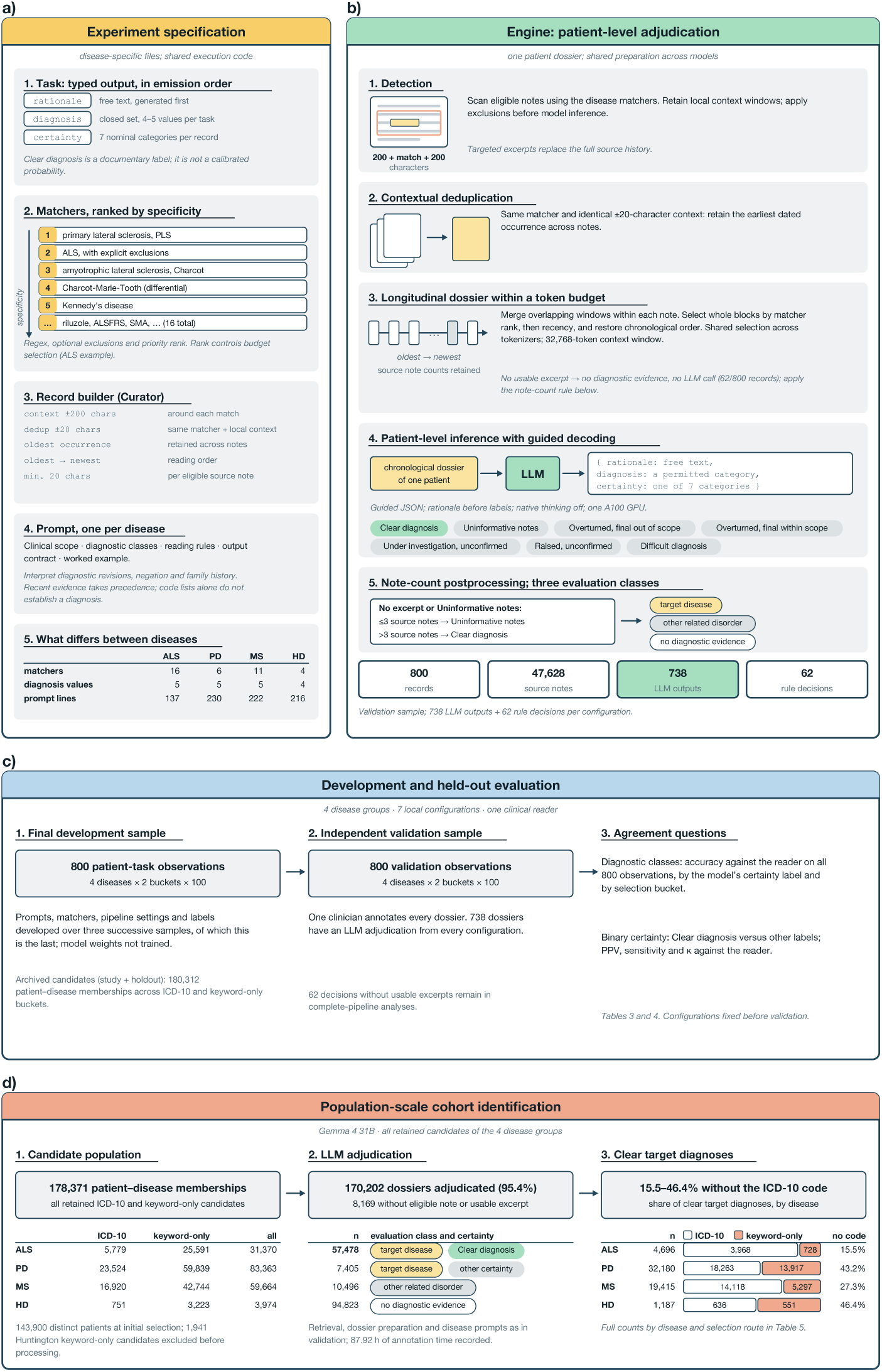
Patient-level phenotyping pipeline, evaluation design and population-scale application. (a) Disease-specific task definitions, ordered matchers, record-builder settings and prompts configure a shared engine for all four diseases. (b) The engine extracts local contexts, removes repeated windows, merges overlapping excerpts and assembles a chronological dossier within the context budget. A local LLM produces a rationale, diagnosis and nominal certainty category. No-excerpt decisions are Non Diagnostic; their certainty and that of originally uninformative LLM outputs follow the source-note-count convention: at most three notes → Uninformative notes; more than three → Clear diagnosis. (c) The final development sample, 800 annotated patient–task observations, is followed by evaluation on 800 independent validation observations annotated by one clinician, with 738 LLM adjudications and 62 rule decisions per configuration. Diagnostic agreement and binary certainty agreement are distinct outcomes. (d) Gemma 4 31B, the configuration retained after development, is applied to the 178,371 patient–disease memberships retained for population-scale analysis; 170,202 (95.4%) receive an LLM adjudication, grouped into the evaluation classes of panel b. Bars split the clear target diagnoses of each disease group between patients with the corresponding ICD-10 code and patients selected by keywords alone; the percentage is the share without the code (Table 5). ALS, PD, MS and HD designate the four disease groups: ALS or other motor neuron diseases, parkinsonian syndromes, multiple sclerosis, and Huntington disease or other choreas.

## Methods

### Study design and data source

This retrospective study used the clinical data warehouse (Entrepôt de Données de Santé, EDS) of Assistance Publique–Hôpitaux de Paris (AP-HP). AP-HP comprises 38 university hospitals across the Greater Paris area, with more than 22,000 beds and 1.5 million hospitalisations each year, which share a common electronic health record software (ORBIS, Dedalus Healthcare). The warehouse gathers the data of patients hospitalised or followed as outpatients, including clinical documents such as hospitalisation and consultation reports, and the ICD-10 codes recorded for hospital stays. It was authorised by the French data protection authority (CNIL; deliberation 2017-013, 19 January 2017; request 1980120).

### Ethics and regulatory approvals

This study was conducted within the PRODROBRAIN project, which received a favourable opinion from the French Ethics and Scientific Committee for Research, Studies and Evaluations in the Field of Health (CESREES; 13 March 2025) and was authorised by the French data protection authority (CNIL; decision DR-2025-114, 22 May 2025). The Scientific and Ethics Committee of the AP-HP clinical data warehouse (IRB00011591) gave a favourable opinion on 19 September 2025. In accordance with French regulation, written consent was not required: patients are informed of the secondary use of their data, and those who object are excluded. Data were pseudonymised and analysed within the AP-HP secure environment.

### Participants

The PRODROBRAIN extraction was performed with Cohort360, the cohort-building tool of the warehouse [8]. It included patients meeting at least one of two criteria. The first was at least one clinical document, of any type, retrieved by one of six free-text expressions in French: “sclérose en plaques” (multiple sclerosis) and its abbreviation “SEP”, “sclérose latérale amyotrophique” (amyotrophic lateral sclerosis) and its abbreviation “SLA”, “Parkinson” or “Huntington”. The second was at least one hospital stay with an ICD-10 code G10, G12, G20 or G35 as principal, related or associated diagnosis. The extraction comprised 162,095 patients.

The free-text criterion proved broader than intended. According to the Cohort360 user documentation, the search stems words and interprets a space between two words as OR, so a multi-word expression also retrieved documents containing only one of its words, such as the French word for sclerosis, lateral or plaques. We therefore re-selected candidates among the extracted patients, with explicit criteria applied separately for each disease group. Bucket A contains the patients with a corresponding ICD-10 code in any diagnostic position: G12 for ALS and other motor neuron diseases, G35 for multiple sclerosis, G20–G22 for Parkinson disease and parkinsonian syndromes, and G10 for Huntington disease. G12 extends beyond ALS alone and G20–G22 beyond idiopathic Parkinson disease. Bucket B contains the patients without such a code who have at least one note matched by a disease-specific set of regular expressions.

The 131 expressions (29 for ALS/MND, 42 for multiple sclerosis, 46 for Parkinson and 14 for Huntington) cover disease names with their abbreviations and spelling variants, clinical forms and related syndromes of the same disease group, and disease-specific treatments. They are matched case-insensitively against the full text of the notes, before the matcher-specific excerpt exclusions. They are written to match French text; we describe them by disease group, with the reconstruction of the initial search, in Supplementary Table S19. The re-selection retained 143,900 distinct candidates; the other 18,195 extracted patients had neither a target code nor a regex match and were not analysed. A code-positive patient can enter the candidate population without an eligible note or usable excerpt.

Selection and dossier preparation consider the 37 note-type values listed verbatim in Supplementary Table S18. A note is eligible if its type is one of the listed values. These types encompass hospitalisation and consultation reports, correspondence, prescriptions, emergency records and other clinical documents. Counting candidate patients includes eligible notes regardless of length; dossier preparation separately requires a minimum note length of 20 characters and applies its excerpt filters.

The initial 162,095 patients were partitioned globally into 80% study and 20% holdout using a random seed, with each patient’s assignment shared across disease groups. Development proceeded in three annotation rounds, each on a distinct sample of patient–task observations. Over these rounds we refined the prompts, matchers and pipeline settings, and revised the labels themselves, in particular the certainty labels; no model weights were trained. The development sample referred to in this article is that of the last round: 800 observations, 100 per disease/bucket, annotated with the labels used for validation. After fixing the prompts, matchers, pipeline settings and labels, we evaluated a separate, equally sized validation sample drawn from the holdout partition. We report the source partitions and the validation dossiers in Table 1, and the population counts in Supplementary Table S17.

**Table 1.** Source populations and selection buckets, by disease. Counts describe the initial candidate populations, their study/holdout partition, and the validation sample selected for annotation. The Huntington keyword-only count precedes the exclusion described in Table 5. Note counts describe the source dossiers of each validation bucket, as median (interquartile range).

| **Characteristic** | **ALS / MND** | **Parkinson** | **Multiple sclerosis** | **Huntington** | **All disease groups** |
|---|---|---|---|---|---|
| ICD-10 code(s) for bucket A | G12 | G20–G22 | G35 | G10 | — |
| Bucket A: corresponding code | 5,779 | 23,524 | 16,920 | 751 | 46,974 |
| Bucket B: text only | 25,591 | 59,839 | 42,744 | 5,164 | 133,338 |
| **Candidates: study + holdout** | **31,370** | **83,363** | **59,664** | **5,915** | **180,312** |
| Without the corresponding code, % | 81.6 | 71.8 | 71.6 | 87.3 | 73.9 |
| Holdout candidates: A / B | 1,168 / 5,222 | 4,750 / 11,966 | 3,434 / 8,475 | 140 / 1,040 | 9,492 / 26,703 |
| Study candidates: A / B | 4,611 / 20,369 | 18,774 / 47,873 | 13,486 / 34,269 | 611 / 4,124 | 37,482 / 106,635 |
| Validation sample: A / B | 100 / 100 | 100 / 100 | 100 / 100 | 100 / 100 | 400 / 400 |
| Source notes per validation dossier, median (IQR): A | 40.5 (19–76.8) | 28.5 (13.8–64.3) | 53.5 (21.5–101.8) | 34.5 (13–68.3) | 38.5 (15–77.3) |
| Source notes per validation dossier, median (IQR): B | 46 (19.5–84) | 30 (13.8–64.3) | 29.5 (11.5–80.3) | 31 (8.8–86.3) | 34 (13–80) |

### Adjudication task

For each disease, the model was asked to determine which diagnosis was supported by a patient’s longitudinal dossier. The input consisted of dated excerpts retrieved with disease-specific matchers, deduplicated and assembled in chronological order (Figure 1). Matchers covered diagnostic terms, related conditions and treatment mentions; their role was to retrieve evidence for interpretation. The model was instructed to reconcile successive assessments, distinguish the patient’s diagnosis from hypotheses, negation and family history, and account for later diagnostic revisions. It returned a short rationale, one diagnostic label and a secondary label describing documentary certainty.

The four tasks use 37 matchers: 16 for ALS/MND, 11 for multiple sclerosis, 6 for Parkinson and 4 for Huntington (Supplementary Table S1). The four prompts are written in French, the language of the clinical notes. We show an abridged English translation of the ALS/MND prompt in Supplementary Figure S2 and give the English translation of its instructions in the Supplementary Appendix; to protect patient confidentiality, its few-shot examples, short dossiers derived from clinical cases, are not reproduced.

### Annotation, diagnostic and certainty labels

One clinician, a co-author, annotated each validation observation. The reader had access to the full text of the patient’s notes among the 37 eligible types, with regex-detected mentions highlighted, and recorded one diagnosis among the 16 labels of the four tasks and one of the seven certainty labels. The annotation interface does not display model outputs.

Diagnostic labels are mapped to the three task-specific classes in Table 2: the target disease, a differential class of other in-scope conditions, and no diagnostic evidence. ALS is the ALS/MND target; other named motor neuron diseases and undetermined motor neuron involvement form its differential category. Multiple sclerosis is distinguished from the other in-scope demyelinating and inflammatory conditions: clinically or radiologically isolated syndromes, retrobulbar optic neuritis, and conditions that can mimic multiple sclerosis, such as myelin oligodendrocyte glycoprotein antibody-associated disease (MOGAD), neurosarcoidosis and central nervous system lupus. The Parkinson target is a single label that groups idiopathic Parkinson disease with the named atypical parkinsonian syndromes, also degenerative: progressive supranuclear palsy, multiple system atrophy, dementia with Lewy bodies and corticobasal degeneration. Other parkinsonian syndromes, such as drug-induced (including neuroleptic-induced) and vascular parkinsonism, form the differential class. Huntington disease is distinguished from other choreas. No diagnosis and medication-only mentions are grouped as no diagnostic evidence. A reader label that belongs to another disease group counts as no diagnostic evidence for the task at hand; this concerned 48 of the 800 validation observations.

Seven certainty labels are shared by the four tasks (Table 2): Clear diagnosis; Uninformative notes; Diagnosis overturned, with a final diagnosis either out of scope or within scope; Under investigation, unconfirmed; Raised, unconfirmed; and Difficult diagnosis. A diagnosis is overturned when a clearly established position is later reversed in the record: if the final diagnosis lies outside the task’s scope, the model reports the original diagnosis with the out-of-scope label, and if it remains within scope, the model reports the final diagnosis. An observation carrying the out-of-scope label is counted as no diagnostic evidence, for the reader and for the models: the diagnosis reported with this label is no longer held at the end of the record. Under investigation denotes a diagnostic work-up still open when the record ends; Raised denotes a work-up that is opened and no longer mentioned before any clear diagnosis. The nominal certainty label is kept separate from diagnosis: diagnostic accuracy and κ use the diagnostic mapping, and documentary certainty is analysed separately.

**Table 2.**
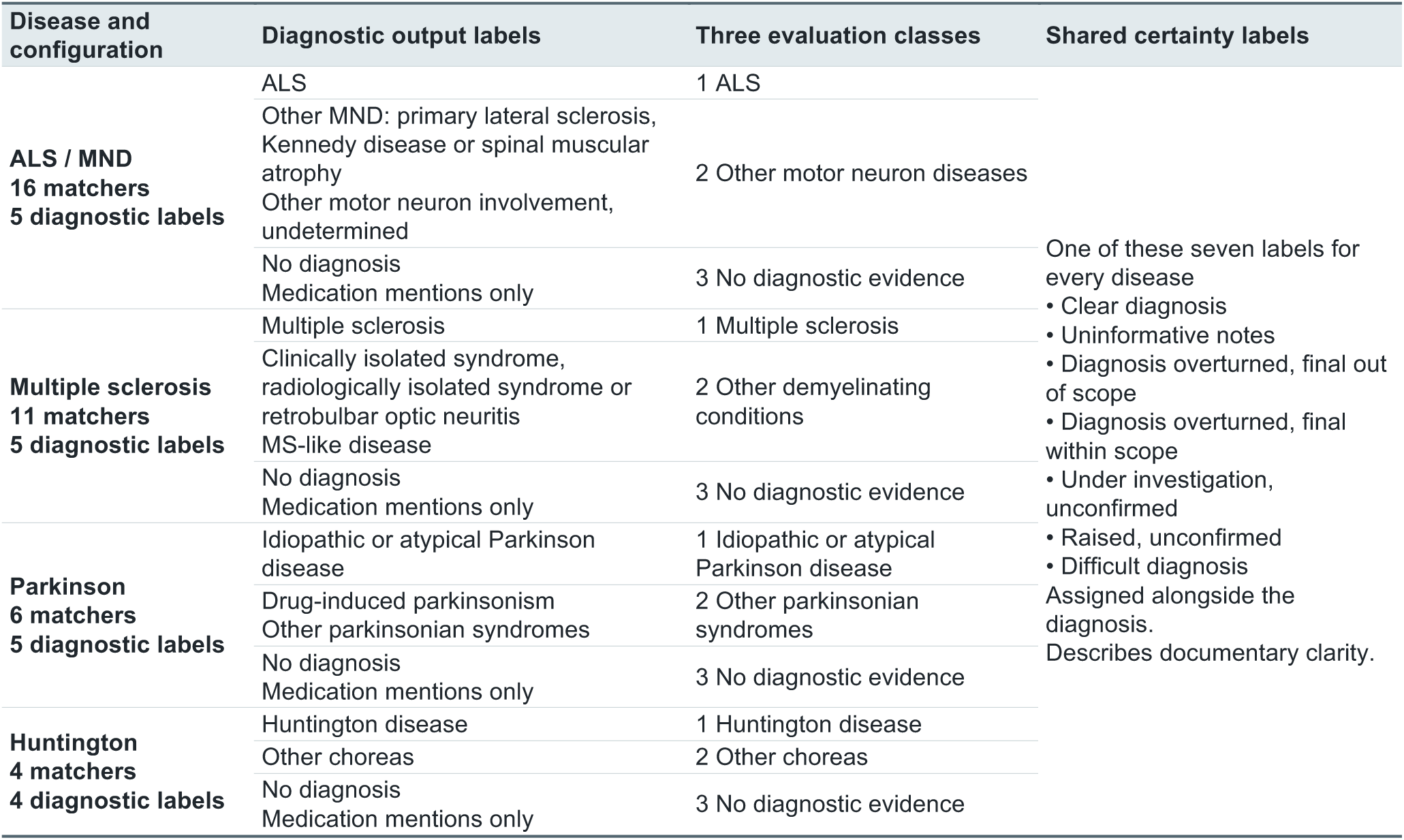
Adjudication tasks and the disease-specific evaluation classes across four tasks. Each disease block shows its matcher count and diagnostic output vocabulary, followed by the three classes used to evaluate the models against the reader. Read the diagnostic regrouping from left to right. The seven certainty labels in the final column apply to all four diseases. A diagnosis overturned in favour of an out-of-scope condition is reported with its original diagnostic label, and counted in class 3 in the evaluation; one overturned within scope is reported with the final diagnosis. All labels are shown in English.

| **Disease and configuration** | **Diagnostic output labels** | **Three evaluation classes** | **Shared certainty labels** |
|---|---|---|---|
| **ALS / MND**<br>**16 matchers**<br>**5 diagnostic labels** | ALS | 1 ALS | One of these seven labels for every disease<br>• Clear diagnosis<br>• Uninformative notes<br>• Diagnosis overturned, final out of scope<br>• Diagnosis overturned, final within scope<br>• Under investigation, unconfirmed<br>• Raised, unconfirmed<br>• Difficult diagnosis<br>Assigned alongside the diagnosis.<br>Describes documentary clarity. |
|  | Other MND: primary lateral sclerosis, Kennedy disease or spinal muscular atrophy<br>Other motor neuron involvement, undetermined | 2 Other motor neuron diseases |  |
|  | No diagnosis<br>Medication mentions only | 3 No diagnostic evidence |  |
| **Multiple sclerosis**<br>**11 matchers**<br>**5 diagnostic labels** | Multiple sclerosis | 1 Multiple sclerosis |  |
|  | Clinically isolated syndrome, radiologically isolated syndrome or retrobulbar optic neuritis<br>MS-like disease | 2 Other demyelinating conditions |  |
|  | No diagnosis<br>Medication mentions only | 3 No diagnostic evidence |  |
| **Parkinson**<br>**6 matchers**<br>**5 diagnostic labels** | Idiopathic or atypical Parkinson disease | 1 Idiopathic or atypical Parkinson disease |  |
|  | Drug-induced parkinsonism<br>Other parkinsonian syndromes | 2 Other parkinsonian syndromes |  |
|  | No diagnosis<br>Medication mentions only | 3 No diagnostic evidence |  |
| **Huntington**<br>**4 matchers**<br>**4 diagnostic labels** | Huntington disease | 1 Huntington disease |  |
|  | Other choreas | 2 Other choreas |  |
|  | No diagnosis<br>Medication mentions only | 3 No diagnostic evidence |  |

### Record preparation and model configurations

Disease-specific matchers retrieve a 200-character context on each side of a match; exclusions operate within the local context. A patient has no usable excerpt when no match is retained in the eligible notes, for instance when every match is discarded by such an exclusion. In the keyword-only groups of the validation sample, this was the case of the 17 ALS/MND patients without usable excerpt, for whom every match was the antibody name “anti-SLA” or an administrative reference line containing “SLA”, and of the 21 Huntington patients, for whom it was an administrative letterhead; there were none for multiple sclerosis or Parkinson (matchers and exclusions in Supplementary Table S1; counts by group in Table S16). Copied text is pervasive in clinical notes and costly for language-model processing [9] (preprint): exact deduplication compares 20 characters on each side, after which overlapping excerpts are merged. Dossiers are assembled chronologically, with unknown dates last and matcher priority guiding context selection when the budget is reached. This selection is made once for all the configurations of a disease/bucket group, retaining only the excerpts that fit the context of every model, so that the seven configurations receive the same dossier.

The seven configurations are Gemma 3 27B, Gemma 4 31B, Gemma 4 26B-A4B, Qwen 3.5 27B, Qwen 3.6 35B-A3B, Qwen 3.8 27B and Muse Glimmer 30B. The retained campaign uses FP8 variants with local Slurm/vLLM deployment on one A100 GPU and a batch size of 16. Maximum model context is 32,768 tokens and the generation budget 1,024 tokens; native reasoning modes are disabled. Each task is declared as an ordered set of typed labels, from which a JSON schema is derived. Generation is constrained to this schema with the XGrammar engine [10], and the rationale is produced before the diagnostic and certainty labels. The validation exports contain no technical error or missing diagnostic output. Throughput is the number of completed LLM outputs divided by the recorded LLM annotation time of the eight validation jobs of a configuration, loading and preparation excluded (Supplementary Methods).

### Source-note-count rule for documentary certainty

A source-note-count rule, a convention adopted by the clinicians, is applied after the raw output is recorded, to two groups: records with no usable excerpt, for which no LLM call is made, and completed LLM outputs originally labelled Uninformative notes. At most three source notes, including exactly three, retain Uninformative notes; strictly more than three receive Clear diagnosis. The rule and its threshold of three notes were fixed on the development sample, before validation. Counts refer to all source notes before retrieval, deduplication and context selection. No-excerpt decisions receive Non Diagnostic, and the LLM’s diagnostic category is otherwise preserved. Reader labels and raw exported labels are unchanged. No-excerpt decisions are called rule decisions hereafter; they are never counted as LLM adjudications, including when the rule labels them Clear diagnosis.

### Statistical analysis

The outcomes were the positive predictive value (PPV) and sensitivity of the model’s clear target diagnoses, that is the target diagnosis with the certainty label Clear diagnosis, against the reader’s, by disease and selection group; diagnostic agreement on the three classes; agreement on documentary certainty; and the ratio of disagreement between observations not labelled clear and those labelled clear. The unit of analysis was a patient–task observation; two of the 798 patients contributed to two disease tasks. The reader’s annotation was the reference for every model; agreement between readers was not estimated.

Diagnostic agreement was measured by accuracy and Cohen’s κ on the three diagnostic classes. The main analysis uses all 800 decisions (complete pipeline, including decisions made without usable excerpt); the 738 dossiers with a completed LLM output from every configuration (model adjudication) are analysed separately in Supplementary Table S10. For each disease, sensitivity, PPV and F1 contrasted the target disease with the other two classes. Agreement was computed separately on the dossiers that each model labelled Clear diagnosis and on the others, and separately in the ICD-10 buckets and in the keyword-only buckets, the four diseases pooled; in Table S10, we also group dossiers by the reader’s certainty label, which gives every model the same denominators.

For certainty agreement, Clear diagnosis was positive and the six other labels negative; PPV was computed among the model’s clear labels and sensitivity among the reader’s. Certainty results use the labels after the source-note-count rule; we report them for all 800 decisions in Supplementary Table S11, for the LLM-adjudicated dossiers in Table S10, and with the original labels in Table S12. To assess whether the certainty label identified less reliable assignments, we computed the ratio of the disagreement rate on observations not labelled clear to that on observations labelled clear (Figure 2).

**Figure 2.**
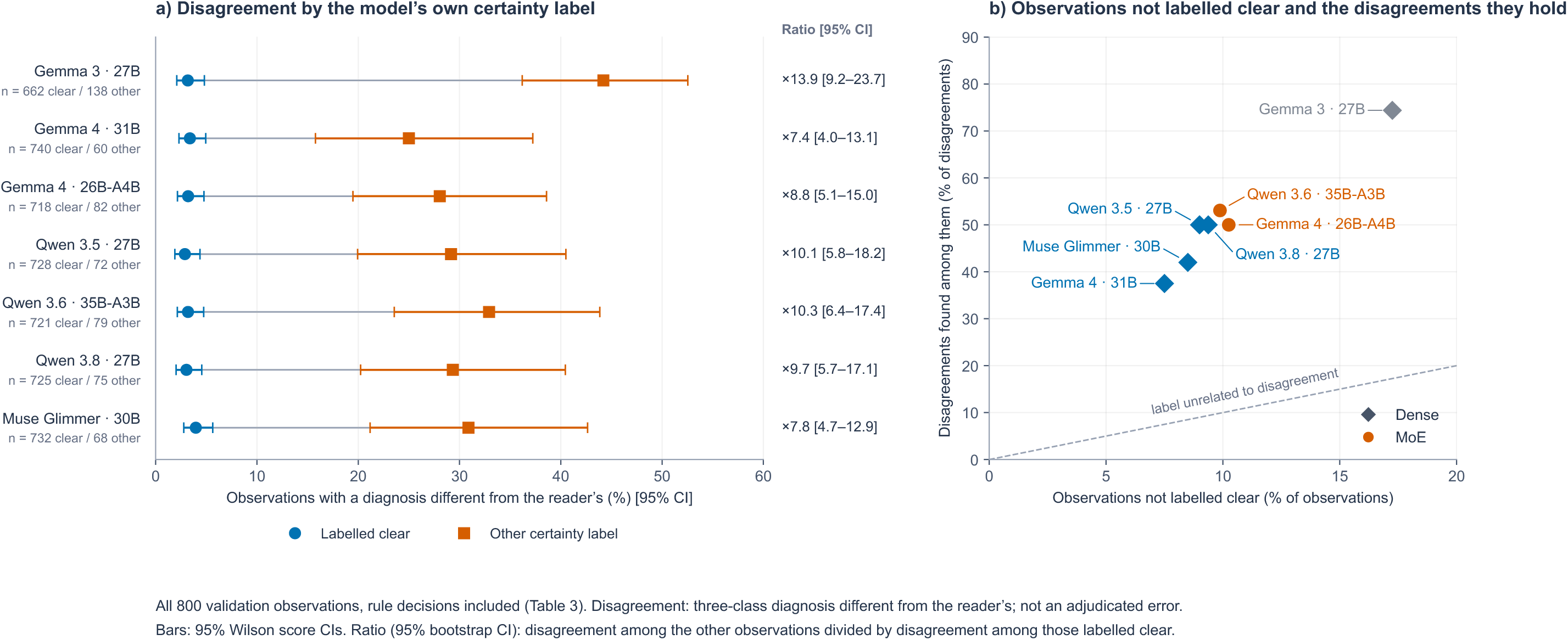
Disagreement with the reader according to the model’s certainty label. All 800 validation observations of Table 3, rule decisions included. (a) Share of observations on which the three-class diagnosis of the configuration differs from the reader’s, among the observations labelled Clear diagnosis and among those carrying another certainty label, with 95% Wilson score intervals; the ratio of the two shares is given on the right with its 95% patient-cluster bootstrap interval. (b) Share of observations not labelled clear for each configuration against the share of its disagreements with the reader found among them; on the diagonal, the label would be unrelated to disagreement. Diamonds denote dense models; circles denote MoE models. A disagreement with the single reader is not an adjudicated error.

We estimated within each disease and selection group the PPV and sensitivity of the model’s clear target diagnoses against the reader’s clear target diagnoses, and, under a broader definition, of target diagnoses at any certainty level. A reader’s clear target diagnosis that the model did not label clear counted as missed. These estimates are reported for the configuration applied at population scale, and for all seven configurations in Supplementary Table S7. Configurations were compared on the eight groups pooled (Supplementary Table S8); because the groups have equal size by design, pooled values compare configurations and do not estimate performance in the candidate population.

Confidence intervals are 95% intervals. For proportions (accuracy, sensitivity, specificity, predictive values and shares of disagreement), they are Wilson score intervals [11]. For Cohen’s κ, F1, ratios and differences between configurations, they are percentile intervals from 5,000 patient-cluster bootstrap replicates: patients are resampled within each disease and selection group, and each replicate uses the same patients for all configurations, so that differences are paired. Differences between configurations are also given with intervals adjusted for the six comparisons of one configuration with the others (Bonferroni). Source-population counts are not used to weight the validation sample’s performance estimates. Details are given in the Supplementary Methods.

### Population-scale cohort identification

Before population-scale processing, we excluded patients from the Huntington keyword-only group if the sole match in their notes was an administrative mention of a rare disease centre whose name includes Huntington; these patients are counted in Table 1 but not in the population-scale results. We processed all retained candidates with the retrieval, dossier preparation and disease-specific prompts used in validation, and Gemma 4 31B, the configuration retained after development, adjudicated the dossiers with usable excerpts. Diagnostic labels are grouped into the three classes of Table 2. Only clear target diagnoses are interpreted as identified cases. As in the validation sample, a diagnosis overturned in favour of an out-of-scope condition is counted as no diagnostic evidence. Counts use the model’s original certainty labels; the source-note-count rule would not change any clear target count. Counting rules and timing are detailed in the Supplementary Methods.

## Results

### Study cohort

The extraction comprised 162,095 patients, of whom 143,900 met the re-selection criteria (Supplementary Figure S1). The four disease populations overlapped (Table 1): 31,370 patients for ALS/MND, 59,664 for multiple sclerosis, 83,363 for parkinsonian syndromes and 5,915 for Huntington disease, with 31,833 patients in more than one group. They sum to 180,312 patient–disease memberships, of which 133,338 (73.9%) had no corresponding ICD-10 code. The validation sample comprised 800 patient–task observations in 798 patients, 100 in each disease and selection group (Supplementary Table S16). The development sample, from the last of the three annotation rounds used to refine the prompts and the labels, has the same design.

The 800 validation observations represented 47,628 source notes, and the 800 development observations 46,024. The median was 37 notes per dossier (interquartile range [IQR], 14–79.3) in the validation sample and 35 (12–77) in the development sample: 38.5 (15–77.3) and 38 (13–77), respectively, in the ICD-10 buckets, and 34 (13–80) and 32.5 (11–77) in the keyword-only buckets (validation sample: Table 1; Figure 3a). At most three notes were available for 52 and 56 dossiers, respectively. These counts describe source notes before context retrieval.

### Agreement with the reader on the validation sample

We evaluated all 800 validation observations, 100 in each disease and selection group. Every configuration returned an LLM adjudication for 738 of them. The other 62 had no usable excerpt: no LLM call was made and the pipeline returned no diagnostic evidence (24 in the ICD-10 buckets and 38 in the keyword-only buckets; by disease, Supplementary Table S16). The reader assigned no in-scope diagnosis to any of these patients, so these rule decisions agreed with the reader for every configuration; the source-note-count rule labelled 54 of them clear and 8 uninformative. Over the 800 observations, the diagnosis of the complete pipeline was the reader’s for 89.8–95.0% of observations, depending on the configuration (Table 3). On the 738 LLM-adjudicated dossiers alone, accuracy was 88.9–94.6% (Supplementary Table S10; by disease, Tables S2, S3, S4 and S5). Because the eight disease and selection groups have the same size by design, whereas keyword-only candidates are far more numerous in the warehouse, these pooled accuracies describe the validation sample and do not estimate accuracy in the candidate population.

**Table 3.** Diagnostic agreement with the reader on the validation sample, by certainty label and selection bucket. Three-class diagnostic accuracy (%) of each configuration against the reader, with 95% Wilson score intervals, on all 800 validation observations. The 62 rule decisions are the same for every configuration: all agree with the reader, and the source-note-count rule labels 54 of them clear and 8 uninformative. Labelled clear is the number of observations carrying the label Clear diagnosis after that rule; the next two columns give the accuracy on these observations and on the others (800 minus the clear count), which carry one of the six other certainty labels. The ICD-10 buckets and the keyword-only buckets each hold 400 observations, the four diseases pooled; the reader assigned the target disease to 337 and 66 of them, respectively. Outputs per hour is the throughput of the LLM annotation phase over the eight validation jobs of a configuration, loading and preparation excluded.

| **Model** | **All observations<br>Accuracy, % [95% CI]** | **Labelled clear, n (%)** | **Labelled clear<br>Accuracy, % [95% CI]** | **Other certainty labels<br>Accuracy, % [95% CI]** | **ICD-10 buckets<br>Accuracy, % [95% CI]** | **Keyword-only buckets<br>Accuracy, % [95% CI]** | **Outputs per hour** |
|---|---|---|---|---|---|---|---|
| Gemma 3 27B | 89.8 [87.5–91.7] | 662 (82.8) | 96.8 [95.2–97.9] | 55.8 [47.5–63.8] | 92.8 [89.8–94.9] | 86.8 [83.1–89.7] | 1,878 |
| Gemma 4 31B | 95.0 [93.3–96.3] | 740 (92.5) | 96.6 [95.1–97.7] | 75.0 [62.8–84.2] | 97.0 [94.8–98.3] | 93.0 [90.1–95.1] | 1,279 |
| Gemma 4 26B-A4B | 94.3 [92.4–95.7] | 718 (89.8) | 96.8 [95.2–97.9] | 72.0 [61.4–80.5] | 96.0 [93.6–97.5] | 92.5 [89.5–94.7] | 6,653 |
| Qwen 3.5 27B | 94.8 [93.0–96.1] | 728 (91.0) | 97.1 [95.6–98.1] | 70.8 [59.5–80.1] | 95.8 [93.3–97.3] | 93.8 [90.9–95.7] | 1,745 |
| Qwen 3.6 35B-A3B | 93.9 [92.0–95.3] | 721 (90.1) | 96.8 [95.3–97.9] | 67.1 [56.1–76.4] | 95.3 [92.7–96.9] | 92.5 [89.5–94.7] | 8,215 |
| Qwen 3.8 27B | 94.5 [92.7–95.9] | 725 (90.6) | 97.0 [95.4–98.0] | 70.7 [59.6–79.8] | 96.8 [94.5–98.1] | 92.3 [89.2–94.5] | 1,665 |
| Muse Glimmer 30B | 93.8 [91.9–95.2] | 732 (91.5) | 96.0 [94.4–97.2] | 69.1 [57.4–78.8] | 95.3 [92.7–96.9] | 92.3 [89.2–94.5] | 2,033 |

Accuracy depended on the certainty label. After the source-note-count rule, which relabelled 29–122 LLM outputs as clear depending on the configuration (Supplementary Table S12), 82.8–92.5% of the 800 observations were labelled Clear diagnosis, compared with 92.5% for the reader. On the observations labelled clear, the diagnosis of a configuration was the reader’s for 96.0–97.1%; on the others, for 55.8–75.0% (Table 3). On the LLM-adjudicated dossiers alone, these accuracies were 95.7–96.9% and 53.1–71.2% (Supplementary Table S10). Disagreement with the reader was thus 7.4 to 13.9 times as frequent on the observations not labelled clear (Figure 2a; Supplementary Table S9). These observations were 7.5–17.3% of the total and held 37.5–74.4% of the disagreements (Figure 2b). The ratio is not a ranking of configurations: it was highest for Gemma 3 27B, which left the most observations without a clear label and disagreed with the reader on 44.2% of them. Agreement on the certainty label itself was lower than diagnostic agreement, with κ of 0.391–0.587 against 0.816–0.909 (Supplementary Tables S11 and S6; the seven labels of the reader and of Gemma 4 31B are cross-tabulated in Table S15).

Six of the seven configurations differed little in accuracy. Gemma 4 31B, the configuration used for population-scale analysis, and Qwen 3.5 27B had the highest observed accuracies, 95.0% (95% CI, 93.3–96.3%) and 94.8% (95% CI, 93.0–96.1%). The accuracy of five other configurations was within 1.25 percentage points of that of Gemma 4 31B, and the confidence intervals of these paired differences included zero; Gemma 3 27B was 5.25 points lower (95% CI, 3.50 to 7.13) (Supplementary Table S6; confusion counts in Table S14). Gemma 3 27B agreed with the reader as often as the others on the observations labelled clear, but it left 138 of the 800 observations without a clear label, against 60 for Gemma 4 31B. The configurations differed more in the clear target diagnoses they identified: with the eight groups pooled, sensitivity was highest for Gemma 4 31B, 96.3% (95% CI, 93.8–97.8%), and exceeded that of each other configuration by 0.53 to 7.45 percentage points; with intervals adjusted for six comparisons, the difference excluded zero for Gemma 3 27B, Qwen 3.6 35B-A3B and Muse Glimmer 30B (Supplementary Table S8). Throughput differed far more than accuracy, from 1,279 to 8,215 completed outputs per hour (Table 3; Figure 3b). The two mixture-of-experts (MoE) configurations were the fastest: Qwen 3.6 35B-A3B processed 8,215 outputs per hour and Gemma 4 26B-A4B 6,653, against 1,279–2,033 for the five dense configurations, of which Gemma 4 31B was the slowest.

**Figure 3.**
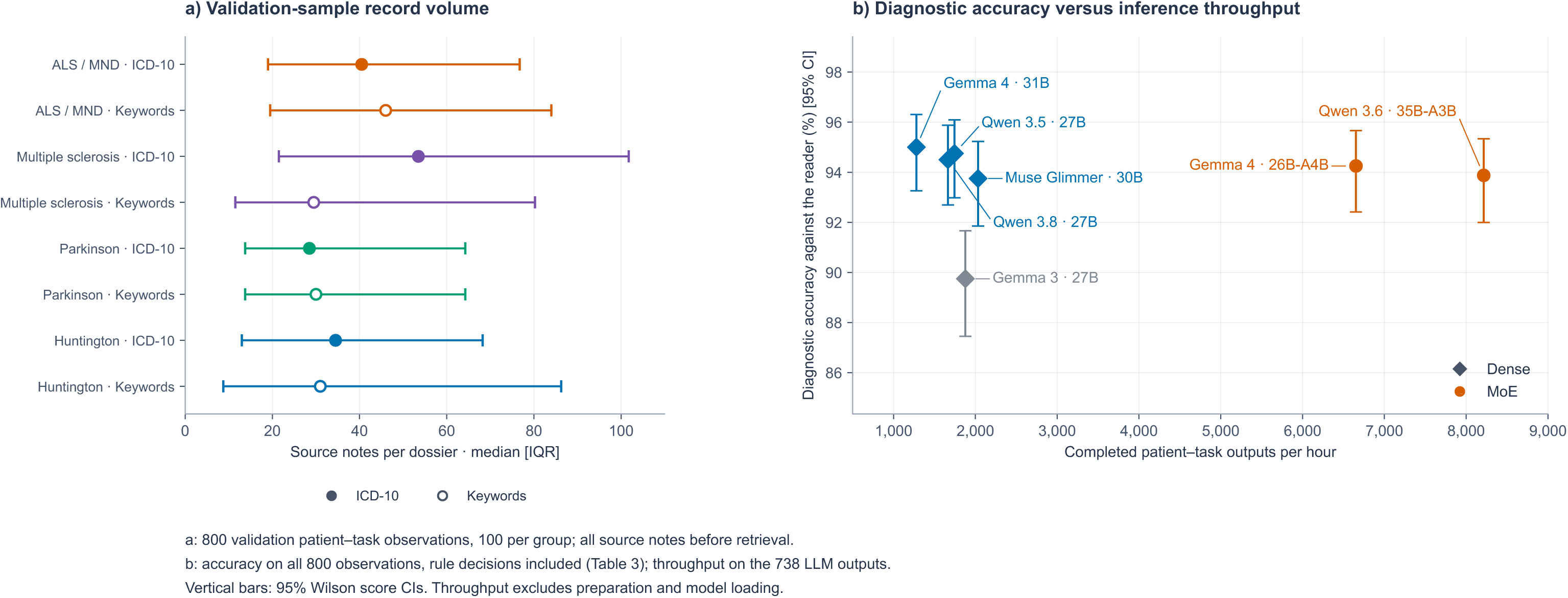
Validation-sample record volume and model throughput. (a) Median and IQR of source notes per dossier in each disease/selection bucket (100 observations each); filled markers denote ICD-10 buckets and open markers keyword-only buckets. (b) Diagnostic accuracy against the reader versus completed patient–task outputs per hour. Points and vertical 95% Wilson score intervals reproduce the All observations column of Table 3, on all 800 validation observations. Diamonds denote dense models; circles denote MoE models. Throughput covers eight validation jobs per configuration and excludes preparation and model loading.

Observed accuracy was higher in the ICD-10 buckets than in the keyword-only buckets for every configuration: 92.8–97.0% against 86.8–93.8% (Table 3). The two buckets differ in what they contain: the reader assigned the target disease to 337 of the 400 ICD-10 observations and to 66 of the 400 keyword-only observations, so accuracy in the keyword-only buckets mainly measures the correct rejection of patients without the target disease. For Gemma 4 31B, we therefore report the positive predictive value (PPV) and sensitivity of the target diagnoses in each disease and selection group, for clear diagnoses and for all certainty labels (Table 4; all seven configurations in Supplementary Table S7). In the keyword-only groups, restricting the cohort to clear diagnoses raised PPV: for multiple sclerosis, Parkinson and Huntington, it was 81.0%, 92.0% and 78.3% with all certainty labels, and 100.0%, 95.0% and 100.0% for clear diagnoses; for ALS/MND, all five target diagnoses of the model were confirmed, three of them clear. Sensitivity in these groups was 83.3–100.0% with all certainty labels and 75.0–100.0% for clear diagnoses; the reader gave 4–20 clear target diagnoses per keyword-only group, so the intervals of these groups are wide. In the ICD-10 groups, the restriction changed little: PPV was 98.9–100.0% with all certainty labels and 97.7–100.0% for clear diagnoses, and sensitivity 88.6–100.0% and 87.4–100.0%.

**Table 4.** Target diagnoses of Gemma 4 31B by disease and selection bucket: clear diagnoses and all certainty labels. The configuration used for population-scale analysis is evaluated on the 100 validation observations of each disease/bucket group (A, ICD-10 code; B, keywords without the corresponding code), rule decisions included. Clear dossiers is the number of dossiers that the model labelled Clear diagnosis, whatever the diagnosis. The clear-case definition requires the target diagnosis with the label Clear diagnosis. The broader definition includes the target diagnosis at any certainty level. A diagnosis overturned in favour of an out-of-scope condition counts as a non-case under both definitions. Under each definition, PPV is the proportion of model cases that the reader also classified as cases, and sensitivity is the proportion of reader cases identified by the model. Brackets give 95% Wilson score intervals.

| **Disease** | **Selection bucket** | **Clear dossiers, n (%)** | **Clear diagnoses** |  | **All certainty labels** |  |
|  |  |  | **PPV, n/N (%) [95% CI]** | **Sensitivity, n/N (%) [95% CI]** | **PPV, n/N (%) [95% CI]** | **Sensitivity, n/N (%) [95% CI]** |
|---|---|---|---|---|---|---|
| **ALS / MND** | A · ICD-10 | 93 (93.0) | 64/65 (98.5) [91.8–99.7] | 64/64 (100.0) [94.3–100.0] | 67/67 (100.0) [94.6–100.0] | 67/67 (100.0) [94.6–100.0] |
|  | B · Keywords only | 94 (94.0) | 3/3 (100.0) [43.9–100.0] | 3/4 (75.0) [30.1–95.4] | 5/5 (100.0) [56.6–100.0] | 5/6 (83.3) [43.6–97.0] |
| **Multiple sclerosis** | A · ICD-10 | 95 (95.0) | 86/88 (97.7) [92.1–99.4] | 86/86 (100.0) [95.7–100.0] | 89/90 (98.9) [94.0–99.8] | 89/90 (98.9) [94.0–99.8] |
|  | B · Keywords only | 88 (88.0) | 11/11 (100.0) [74.1–100.0] | 11/12 (91.7) [64.6–98.5] | 17/21 (81.0) [60.0–92.3] | 17/18 (94.4) [74.2–99.0] |
| **Parkinson** | A · ICD-10 | 94 (94.0) | 76/76 (100.0) [95.2–100.0] | 76/87 (87.4) [78.8–92.8] | 78/78 (100.0) [95.3–100.0] | 78/88 (88.6) [80.3–93.7] |
|  | B · Keywords only | 93 (93.0) | 19/20 (95.0) [76.4–99.1] | 19/20 (95.0) [76.4–99.1] | 23/25 (92.0) [75.0–97.8] | 23/24 (95.8) [79.8–99.3] |
| **Huntington** | A · ICD-10 | 97 (97.0) | 90/90 (100.0) [95.9–100.0] | 90/90 (100.0) [95.9–100.0] | 92/92 (100.0) [96.0–100.0] | 92/92 (100.0) [96.0–100.0] |
|  | B · Keywords only | 86 (86.0) | 13/13 (100.0) [77.2–100.0] | 13/13 (100.0) [77.2–100.0] | 18/23 (78.3) [58.1–90.3] | 18/18 (100.0) [82.4–100.0] |

### Population-scale cohort identification

After the Huntington keyword-only exclusion, 178,371 of the 180,312 initially selected patient–disease memberships entered the pipeline (Table 5). These included 31,370 for ALS/MND, 59,664 for multiple sclerosis, 83,363 for parkinsonian syndromes and 3,974 for Huntington disease. A completed LLM adjudication was obtained for 170,202 memberships (95.4%); the remaining 8,169 had no eligible note or no usable excerpt and required no inference.

The model assigned clear target diagnoses to 4,696 patients for ALS, 19,415 for multiple sclerosis, 32,180 for Parkinson disease or an atypical parkinsonian syndrome, and 1,187 for Huntington disease. Of the 32,180 patients assigned a clear parkinsonian diagnosis, 13,917 (43.2%) had no G20–G22 code. For the other target diagnoses, the numbers without their respective ICD-10 codes were 728 (15.5%) for ALS, 5,297 (27.3%) for multiple sclerosis and 551 (46.4%) for Huntington disease. Text-based selection thus identified clear diagnoses beyond those reachable through the corresponding diagnostic codes.

The target label was also returned with a non-clear certainty label for 523 ALS, 3,236 multiple sclerosis, 3,354 Parkinson and 292 Huntington dossiers: diagnoses under investigation, raised without confirmation, difficult or overturned within scope. They are not counted as identified cases. A further 379 ALS, 403 multiple sclerosis, 939 Parkinson and 25 Huntington dossiers carried the target label with a diagnosis overturned in favour of an out-of-scope condition, and are counted as no diagnostic evidence.

The two selection routes differed in yield and in documentary certainty. Depending on the disease, a clear target diagnosis was assigned to 68.7–84.7% of ICD-10 candidates and to 2.8–23.3% of keyword-only candidates. Among the dossiers assigned to the target disease, the certainty was not clear for 2.9–3.9% in the ICD-10 buckets, compared with 15.8–35.5% in the keyword-only buckets. Across the four diseases, 10,496 completed adjudications assigned another in-scope condition and 94,823 were counted as no diagnostic evidence.

In total, 87.92 hours of annotation were recorded (Table 5).

**Table 5.**
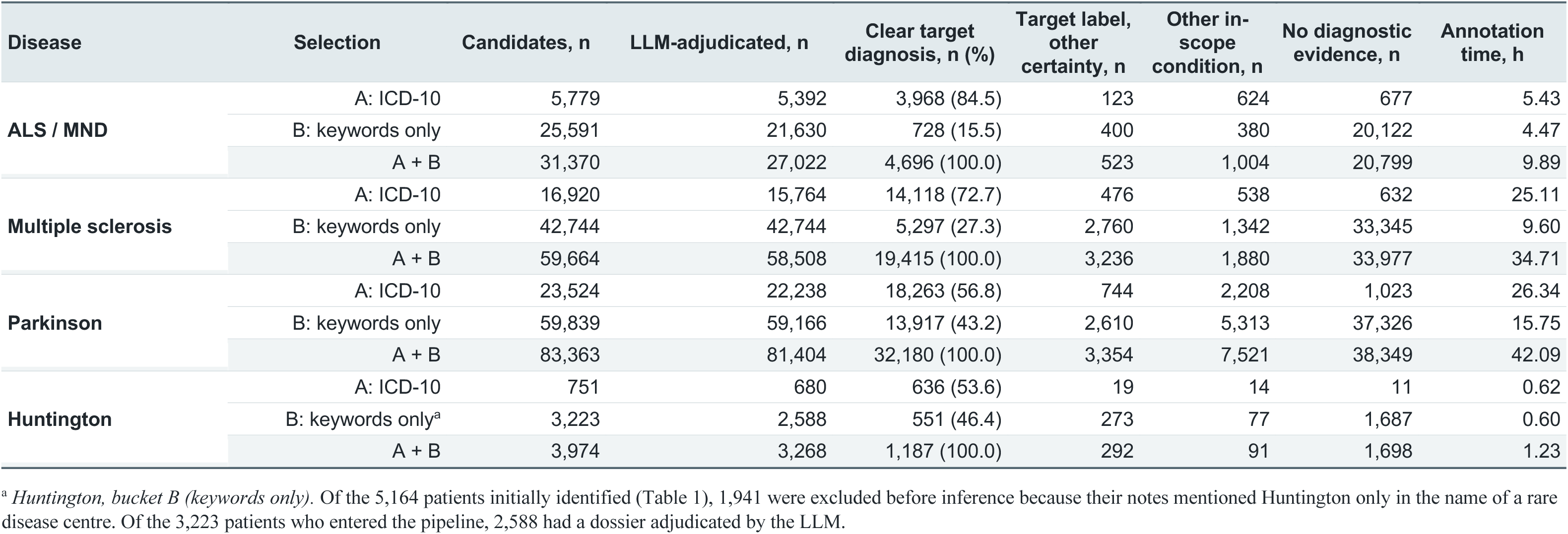
Cohort identification and annotation time by disease and selection route. Population-scale outputs of Gemma 4 31B. Bucket A uses the corresponding ICD-10 code; bucket B uses keywords without that code; A + B is their union. The Candidates column counts patients who entered the pipeline. Those without an eligible note or a usable excerpt received no LLM adjudication. Clear target diagnosis counts the disease-specific target label with the certainty label Clear diagnosis; its percentage is the share of the disease A + B total, so the bucket B value is the proportion of clear target diagnoses without the corresponding ICD-10 code. Target label, other certainty counts the target label with a non-clear certainty label other than Diagnosis overturned, final out of scope; these are not identified cases. As in the validation sample, a diagnosis overturned in favour of an out-of-scope condition is counted under No diagnostic evidence, whatever its diagnostic label. The four output columns partition the LLM-adjudicated dossiers. Annotation time sums the recorded LLM annotation phases and excludes document preparation, model loading and pauses between runs. Recorded times for the parkinsonian syndromes group and for the cohort overall are lower bounds because the logs omit time from interrupted annotation phases. Counts are distinct within a disease, but totals across diseases are memberships rather than unique patients.

| **Disease** | **Selection** | **Candidates, n** | **LLM-adjudicated, n** | **Clear target diagnosis, n (%)** | **Target label, other certainty, n** | **Other in-scope condition, n** | **No diagnostic evidence, n** | **Annotation time, h** |
|---|---|---|---|---|---|---|---|---|
| **ALS / MND** | A: ICD-10 | 5,779 | 5,392 | 3,968 (84.5) | 123 | 624 | 677 | 5.43 |
|  | B: keywords only | 25,591 | 21,630 | 728 (15.5) | 400 | 380 | 20,122 | 4.47 |
|  | A + B | 31,370 | 27,022 | 4,696 (100.0) | 523 | 1,004 | 20,799 | 9.89 |
| **Multiple sclerosis** | A: ICD-10 | 16,920 | 15,764 | 14,118 (72.7) | 476 | 538 | 632 | 25.11 |
|  | B: keywords only | 42,744 | 42,744 | 5,297 (27.3) | 2,760 | 1,342 | 33,345 | 9.60 |
|  | A + B | 59,664 | 58,508 | 19,415 (100.0) | 3,236 | 1,880 | 33,977 | 34.71 |
| **Parkinson** | A: ICD-10 | 23,524 | 22,238 | 18,263 (56.8) | 744 | 2,208 | 1,023 | 26.34 |
|  | B: keywords only | 59,839 | 59,166 | 13,917 (43.2) | 2,610 | 5,313 | 37,326 | 15.75 |
|  | A + B | 83,363 | 81,404 | 32,180 (100.0) | 3,354 | 7,521 | 38,349 | 42.09 |
| **Huntington** | A: ICD-10 | 751 | 680 | 636 (53.6) | 19 | 14 | 11 | 0.62 |
|  | B: keywords only<sup>a</sup> | 3,223 | 2,588 | 551 (46.4) | 273 | 77 | 1,687 | 0.60 |
|  | A + B | 3,974 | 3,268 | 1,187 (100.0) | 292 | 91 | 1,698 | 1.23 |

<sup>a</sup> *Huntington, bucket B (keywords only).* Of the 5,164 patients initially identified (Table 1), 1,941 were excluded before inference because their notes mentioned Huntington only in the name of a rare disease centre. Of the 3,223 patients who entered the pipeline, 2,588 had a dossier adjudicated by the LLM.

## Discussion

In four neurological disease groups, open-weight LLMs running within the hospital adjudicated patient-level diagnoses from longitudinal notes and stated, for each patient, whether the record supported a clear conclusion. Clear diagnoses agreed closely with a clinician’s, including in patients selected by keywords alone, and disagreements concentrated in the dossiers that the models did not label clear. At population scale, a substantial share of clear diagnoses concerned patients without the corresponding diagnostic code, up to almost half for Huntington disease.

The certainty label changes how the quality of a cohort can be described. A code-based cohort is usually characterised by a single positive predictive value, estimated once for the algorithm and applied to every patient. Here, quality is stated for each patient, and the user can choose between precision and completeness: restricting to clear diagnoses gives a cohort in which each record supports the diagnosis without ambiguity, while the dossiers not labelled clear, a small fraction of the total, are where review is most useful. The restriction matters most where selection is broad, as in the keyword-only groups, in which most candidates do not have the disease. The label describes the record, not the patient, and is not a calibrated probability [12]. Apart from the source-note-count rule, it does not measure how much was written. That clinicians and models agreed less on it than on the diagnosis is expected: how well a record supports a diagnosis cannot be read from the number of mentions, since one sentence can settle the question while many mentions can express hesitation [13]. The choice is nevertheless not neutral. Whether a record states a diagnosis clearly depends on how the patient was followed, and record completeness is associated with health status [7], so patients with a clear label may differ from the others, for example by being followed more closely or at a later stage of disease. Analyses of such cohorts should therefore report how results change when the non-clear dossiers are included.

Previous LLM phenotyping studies have mostly extracted evidence and then applied explicit rules, which suits phenotypes anchored to a single admission [5]. In neurological diseases, the diagnosis emerges over years, and a mention may refer to a hypothesis, a ruled-out diagnosis or a relative [6]. We therefore asked the model for the decision itself, with its rationale, from a chronological dossier, and described the task in words rather than rules. This made it possible to use the same engine and output format for four disease groups, with only the matchers and the task description changing. Supervised models remain an alternative where large labelled corpora exist, and they are faster [13–15]; the approach studied here needs instead a few hundred patient-level annotations per disease, the same annotations that are used to evaluate the cohort.

Text and codes capture different patients. In this warehouse, codes are recorded for hospital stays, so patients followed as outpatients may have a well-documented diagnosis and no code; the clear diagnoses without a code should not be read as coding errors. This is consistent with studies in which adding free text to codes improved case detection [16,17], and with the variable accuracy of code-based definitions of neurological conditions [18]. Text is not a substitute for codes either. Keyword-only selection yields few cases per candidate, and among coded patients the notes sometimes pointed to a related condition or held no diagnostic evidence. In the latter case, we cannot tell a coding error from information recorded outside the notes we read. The two sources are best used together, with the certainty label indicating where they can be trusted.

Running the models inside the hospital is a requirement for clinical notes, and it has a further advantage: open weights with fixed versions allow an evaluation to be repeated with the same model, which a proprietary service whose models change does not allow. Most configurations differed little in accuracy and much more in throughput, so for a given task the choice of model can rest on cost. Because the task description is separate from the model, a newer model can replace the current one without other changes, and the capability of models of a given size has increased steadily [19,20]. Each replacement should be evaluated against the same annotations before use.

This study has limitations. Candidates were limited to patients with a target code or a matching expression, so sensitivity across the whole warehouse is unknown. The reference was a single clinician, and agreement between readers was not measured. Validation groups had equal size by design and were not weighted to the candidate population, and the keyword-only groups contained few clear diagnoses, which gives wide intervals. Prompts were finalised with Gemma 4 models, which may favour them in the comparison. The models read excerpts around matched expressions, not the full record, and the pipeline does not date the diagnosis. Population-scale assignments were not individually verified. The study concerns one hospital network and one language.

Locally deployed open-weight LLMs can build disease cohorts from clinical text alongside diagnostic codes, provided each cohort is reported with its agreement by disease, selection route and certainty label. Evaluation in other health systems and languages is needed to assess transportability.

## Data availability statement

The individual-level data used in this study are pseudonymised clinical records held in the AP-HP clinical data warehouse. In accordance with French data protection regulation, they cannot be shared publicly and are analysed only within the secure environment of the warehouse. Access can be requested through the process described on the warehouse website (eds.aphp.fr) and requires a favourable opinion from the Scientific and Ethics Committee of the warehouse; researchers outside AP-HP must also sign a collaboration agreement. All aggregate data produced in the present work are contained in the manuscript and its supplementary material.

