## Supplementary material for "Open-weight language models for patient-level identification of neurological diseases from clinical notes across a multi-hospital data warehouse: a development, validation and population-scale study"

The validation analyses use 800 patient–task observations: 738 dossiers with a completed LLM adjudication from every configuration and 62 rule decisions, made without an LLM call and identical for every configuration. Every configuration is compared with the annotation of one reader. We document the source populations and their selection criteria in Tables S17–S19.


Contents: Supplementary Methods · Table S1, matchers · Tables S2, S3, S4 and S5, results by disease · Tables S6 and S7, complete pipeline, all certainty labels · Table S8, configurations compared on the pooled groups · Table S9, disagreement by certainty label · Table S10, LLM-adjudicated dossiers by certainty label · Tables S11 and S12, certainty and the note-count rule · Table S13, overturned diagnoses · Tables S14, S15 and S16, counts · Tables S17, S18 and S19 and Figure S1, source populations · Figure S2 and the Appendix, ALS/MND prompt in English translation.


### Supplementary Methods

These paragraphs complete the Methods of the main text.

#### Confidence intervals

Confidence intervals of proportions (accuracy, sensitivity, specificity, predictive values and shares of disagreement) are 95% Wilson score intervals, without continuity correction [1], computed from the numerator and denominator of each proportion. They treat observations as independent. Intervals of Cohen's $\kappa$, F1, ratios and differences between configurations are 95% percentile intervals from 5,000 patient-cluster bootstrap replicates. Patients, rather than observations, are resampled with replacement within each disease and selection group; the two patients who belong to two groups are kept in every replicate, with both of their observations. Each replicate uses the same patients for all configurations, so that differences between configurations are paired; these differences are given with 95% intervals and with intervals adjusted for the six comparisons of one configuration with the others (Bonferroni). No bootstrap interval is given when the estimate is undefined in at least one replicate. Source-population counts are not used to weight the validation sample's performance estimates.

#### Population-scale cohort identification

Before population-scale processing, we excluded patients from the Huntington keyword-only group if the sole match in their notes was an administrative mention of a rare disease centre whose name includes Huntington. These patients are counted in main Table 1, at initial selection; the population-scale results count only those retained for processing. We processed all retained ICD-10 and keyword-only candidates using the same retrieval and dossier preparation procedures as in validation. Gemma 4 31B, selected during development, adjudicated dossiers with usable excerpts using the same disease-specific prompts.

For each disease and selection, we counted candidates, completed LLM adjudications, clear target diagnoses (target label with Clear diagnosis) and target labels carrying another certainty label. Only clear target diagnoses are interpreted as identified cases. Candidates without an eligible note or without a usable excerpt received no LLM adjudication and were not counted as diagnostic outputs. For population-scale counts, we used the model's original certainty labels. No target diagnosis carried the Uninformative notes label, so applying the source-note-count rule would have yielded the same clear target counts in every disease and selection group. Diagnostic labels are grouped into the three classes of main Table 2, with the convention of the validation sample: a diagnosis overturned in favour of an out-of-scope condition is counted as no diagnostic evidence, whatever its diagnostic label. Across diseases, counts are memberships; the known distinct candidate union is reported separately.

We summed the recorded durations of annotation phases, including those recorded after processing resumed. These cumulative GPU hours exclude document preparation, model loading and pauses between runs.

#### Throughput and record volume

Measured throughput divides completed LLM outputs by the sum of annotation_seconds across eight jobs per configuration, converted to hours. This counter includes request-phase waiting and retries but excludes loading and preparation. Note counts describe full source dossiers, before retrieval.

**Supplementary Table S1. Excerpt-retrieval matchers and local exclusions**

The 37 matchers below are the disease-specific retrieval expressions of the validation campaign, listed by disease in rank order. Each matcher is a regular expression written to match French clinical text, with its abbreviations and spelling variants; six of them have a local exclusion, a second expression that discards a match when it is found in the local window. The expressions are not reproduced in this supplement. We describe in English what each matcher retrieves and what each exclusion discards. Expressions are evaluated case-insensitively. Each match retrieves 200 characters on either side; exclusions are applied within this local window. Exact deduplication uses 20 characters on either side. Eligible source notes must contain at least 20 characters. Matcher order guides selection when the context budget is reached. These matchers retrieve passages for LLM interpretation; the earlier candidate-cohort filter is described in Table S19.

| Disease | Rank | Matcher | Mentions retrieved | Local exclusion |
|---|---|---|---|---|
| ALS / MND | 1 | Primary lateral sclerosis | Primary lateral sclerosis, in full or by its French abbreviation | — |
| ALS / MND | 2 | ALS, abbreviation | French abbreviation of amyotrophic lateral sclerosis | The antibody name anti-SLA; an administrative reference line; the phrase for an ALS work-up |
| ALS / MND | 3 | ALS, full name | Amyotrophic lateral sclerosis in full; Charcot disease; the name Charcot alone | — |
| ALS / MND | 4 | Charcot–Marie–Tooth disease | Charcot–Marie–Tooth disease, in full or abbreviated | — |
| ALS / MND | 5 | Kennedy's disease | The name Kennedy, with spelling variants | — |
| ALS / MND | 6 | Multifocal motor neuropathy | Multifocal motor neuropathy, in full or by its French abbreviations | — |
| ALS / MND | 7 | Motor neuropathy | Motor neuropathy, when the word for multifocal does not follow | — |
| ALS / MND | 8 | Lewis–Sumner syndrome | Lewis–Sumner, with spelling variants; the abbreviation MADSAM | — |
| ALS / MND | 9 | Cervical spondylotic myelopathy | Cervical spondylotic myelopathy, with spelling variants | — |
| ALS / MND | 10 | Chronic inflammatory demyelinating polyradiculoneuropathy | Chronic inflammatory demyelinating polyradiculoneuropathy, in full or by its French abbreviation | — |
| ALS / MND | 11 | Other motor neuron diseases | Generic phrases for a disease or an involvement of the motor neurons or of the anterior horn; motor neuronopathy; the abbreviation MND; spinal muscular atrophy; multiple multineuropathy | — |
| ALS / MND | 12 | Motor neuron disease drugs | Riluzole (Rilutek) and edaravone (Radicava) | — |
| ALS / MND | 13 | ALS functional rating scale | The abbreviations ALSFRS and ALSFRS-R | — |
| ALS / MND | 14 | Spinal amyotrophy | The phrase for spinal amyotrophy | A mention of poliomyelitis |
| ALS / MND | 15 | Clinical forms of ALS | Bulbar or spinal form, onset or involvement; respiratory form or onset; pseudobulbar syndrome | — |
| ALS / MND | 16 | GM2 gangliosidosis | Gangliosidosis written close to GM2 | — |
| Multiple sclerosis | 1 | Multiple sclerosis, abbreviation | French abbreviation of multiple sclerosis | The abbreviation followed by “like” (MS-like) |
| Multiple sclerosis | 2 | Multiple sclerosis, full name | Multiple sclerosis in full, with spelling variants | — |
| Multiple sclerosis | 3 | Clinically isolated syndrome | Clinically isolated syndrome, in full or abbreviated; first demyelinating event or episode; first relapse | — |

| Disease | Rank | Matcher | Mentions retrieved | Local exclusion |
| --- | --- | --- | --- | --- |
| Multiple sclerosis | 4 | Retrobulbar optic neuritis | Retrobulbar optic neuritis, in full or by its French abbreviation | — |
| Multiple sclerosis | 5 | Multiple sclerosis drugs | Interferon beta (Avonex, Rebif, Betaferon, Plegridy), natalizumab (Tysabri), ocrelizumab (Ocrevus), ofatumumab (Kesimpta), alemtuzumab (Lemtrada), fingolimod (Gilenya), ozanimod (Zeposia), siponimod (Mayzent), dimethyl fumarate (Tecfidera), teriflunomide (Aubagio), cladribine (Mavenclad) and glatiramer (Copaxone) | — |
| Multiple sclerosis | 6 | Disability scale | The abbreviation EDSS; Kurtzke scale or score | — |
| Multiple sclerosis | 7 | Functional composite | The abbreviation MSFC | — |
| Multiple sclerosis | 8 | Chronic polyradiculoneuropathy | Chronic polyradiculoneuropathy, with or without the words for inflammatory demyelinating, or by its French abbreviation | — |
| Multiple sclerosis | 9 | MOG antibodies | The abbreviations MOG, anti-MOG and MOGAD | — |
| Multiple sclerosis | 10 | Other demyelinating diseases | Demyelinating disease, pathology, abnormality or lesion; demyelinating episode or event; demyelination; myelitis; the abbreviation of multiple sclerosis followed by “like” | — |
| Multiple sclerosis | 11 | Secondary progressive form | The phrase for “secondary progressive” | — |
| Parkinson | 1 | Post-neuroleptic parkinsonian syndrome | The term for “post-neuroleptic”; a parkinsonian term or the word for an iatrogenic effect written close to a mention of neuroleptics; a parkinsonian term written close to a mention of lithium | — |
| Parkinson | 2 | Atypical parkinsonism | Lewy bodies, multiple system atrophy, supranuclear palsy and corticobasal degeneration, in full or abbreviated; atypical parkinsonian syndrome | The word for a work-up |
| Parkinson | 3 | Idiopathic Parkinson disease | Parkinson disease; idiopathic Parkinson disease, in full or abbreviated; parkinsonian patient; the adjective parkinsonian qualified as degenerative or neurodegenerative; the name Parkinson alone, with spelling variants | The phrase for “Parkinson syndrome”; the word for a work-up |
| Parkinson | 4 | Other parkinsonian syndromes | Parkinsonism and the adjective parkinsonian, including drug-induced, iatrogenic, secondary, vascular or post-traumatic parkinsonism; Parkinson syndrome; extrapyramidal syndrome, stiffness, rigidity or hypertonia; plastic rigidity; cogwheel sign; bradykinesia; akinesia; tremor of the extremities; akinetic-rigid syndrome | — |
| Parkinson | 5 | Parkinson drugs | Levodopa (L-dopa), carbidopa and piribedil; the brand names Modopar, Sinemet, Stalevo, Akineton, Artane, Parkinane, Deprenyl, Sifrol and Neupro | — |
| Parkinson | 6 | Parkinson rating scale | The abbreviations UPDRS and MDS-UPDRS | — |
| Huntington | 1 | Huntington disease | Huntington disease; Huntington chorea; the name Huntington alone, with spelling variants | Names of other rare-disease groups listed in an administrative letterhead: lysosomal diseases, intellectual disability of rare cause, neurofibromatoses |
| Huntington | 2 | Other choreas | Hereditary chorea; degenerative chorea; choreic disease; chorea disease, with a spelling variant | — |
| Huntington | 3 | Huntington drugs | Tetrabenazine (Xenazine) and deutetrabenazine (Austedo) | — |
| Huntington | 4 | Huntington rating scale | The abbreviation UHDRS | — |

### Supplementary Table S2. ALS / MND adjudication

Same layout as Table S10a, restricted to the 176 ALS/MND dossiers with a completed LLM output from every configuration. Each model is compared with the reader. Model certainty labels use the source-note-count rule; reader labels are as recorded. Intervals are Wilson score intervals for PPV, sensitivity and accuracy, and patient-cluster bootstrap intervals for κ. NE: κ interval not estimable, a subgroup holding a single diagnostic class in at least one bootstrap replicate. NE*: both bounds of the κ interval coincide with the estimate, so no interval is given. —: not applicable.

| Reader / model | Attempted | Clear diagnosis, n (%) | Binary certainty<br>PPV (%) / sensitivity (%) / κ | Clear diagnosis<br>Accuracy (%) / κ | Other certainty labels<br>Accuracy (%) / κ | Overall<br>Accuracy (%) / κ |
| --- | --- | --- | --- | --- | --- | --- |
| Reader | 176 | 160 (90.9) | — | — | — | — |
| Gemma 3 27B | 176 | 134 (76.1) | 95.52 [90.58–97.93] / 80.00 [73.13–85.46] / 0.245 [0.083–0.407] | 97.01 [92.58–98.83] / 0.947 [0.892–0.987] | 50.00 [35.53–64.47] / 0.249 [0.051–0.437] | 85.80 [79.87–90.19] / 0.761 [0.676–0.840] |
| Gemma 4 31B | 176 | 164 (93.2) | 93.90 [89.14–96.65] / 96.25 [92.06–98.27] / 0.380 [0.116–0.612] | 100.00 [97.71–100.00] / 1.000 [NE*] | 91.67 [64.61–98.51] / 0.824 [NE] | 99.43 [96.85–99.90] / 0.990 [0.969–1.000] |
| Gemma 4 26B-A4B | 176 | 155 (88.1) | 94.19 [89.33–96.92] / 91.25 [85.85–94.72] / 0.307 [0.088–0.506] | 99.35 [96.44–99.89] / 0.988 [0.964–1.000] | 80.95 [60.00–92.33] / 0.702 [0.420–0.929] | 97.16 [93.52–98.78] / 0.950 [0.903–0.990] |
| Qwen 3.5 27B | 176 | 160 (90.9) | 95.00 [90.44–97.44] / 95.00 [90.44–97.44] / 0.450 [0.207–0.662] | 100.00 [97.66–100.00] / 1.000 [NE*] | 75.00 [50.50–89.82] / 0.621 [0.297–0.904] | 97.73 [94.30–99.11] / 0.960 [0.918–0.990] |
| Qwen 3.6 35B-A3B | 176 | 157 (89.2) | 94.27 [89.47–96.96] / 92.50 [87.35–95.66] / 0.334 [0.099–0.549] | 100.00 [97.61–100.00] / 1.000 [NE*] | 78.95 [56.67–91.49] / 0.664 [0.346–0.921] | 97.73 [94.30–99.11] / 0.960 [0.920–0.990] |
| Qwen 3.8 27B | 176 | 160 (90.9) | 95.00 [90.44–97.44] / 95.00 [90.44–97.44] / 0.450 [0.207–0.662] | 100.00 [97.66–100.00] / 1.000 [NE*] | 75.00 [50.50–89.82] / 0.617 [0.233–0.908] | 97.73 [94.30–99.11] / 0.960 [0.919–0.990] |
| Muse Glimmer 30B | 176 | 164 (93.2) | 95.12 [90.67–97.51] / 97.50 [93.75–99.02] / 0.535 [0.280–0.740] | 99.39 [96.63–99.89] / 0.989 [0.966–1.000] | 66.67 [39.06–86.19] / 0.520 [NE] | 97.16 [93.52–98.78] / 0.950 [0.902–0.990] |

#### Supplementary Table S3. Multiple sclerosis adjudication

Same layout and definitions as Table S2, on the 197 multiple sclerosis dossiers.

| Reader / model | Attempted | Clear diagnosis, n (%) | Binary certainty<br>PPV (%) / sensitivity (%) / κ | Clear diagnosis<br>Accuracy (%) / κ | Other certainty labels<br>Accuracy (%) / κ | Overall<br>Accuracy (%) / κ |
| --- | --- | --- | --- | --- | --- | --- |
| Reader | 197 | 181 (91.9) | — | — | — | — |
| Gemma 3 27B | 197 | 162 (82.2) | 99.38 [96.59–99.89] / 88.95 [83.55–92.73] / 0.537 [0.354–0.696] | 98.77 [95.61–99.66] / 0.977 [0.942–1.000] | 54.29 [38.19–69.53] / 0.097 [-0.147–0.358] | 90.86 [86.02–94.14] / 0.831 [0.756–0.902] |
| Gemma 4 31B | 197 | 181 (91.9) | 97.24 [93.70–98.81] / 97.24 [93.70–98.81] / 0.660 [0.423–0.843] | 98.34 [95.24–99.43] / 0.969 [0.929–1.000] | 68.75 [44.40–85.84] / 0.490 [0.119–0.820] | 95.94 [92.19–97.93] / 0.925 [0.870–0.972] |
| Gemma 4 26B-A4B | 197 | 175 (88.8) | 98.29 [95.08–99.42] / 95.03 [90.82–97.36] / 0.651 [0.445–0.817] | 97.71 [94.27–99.11] / 0.957 [0.913–0.990] | 59.09 [38.73–76.74] / 0.367 [0.066–0.670] | 93.40 [89.04–96.10] / 0.879 [0.814–0.936] |
| Qwen 3.5 27B | 197 | 179 (90.9) | 97.77 [94.40–99.13] / 96.69 [92.96–98.47] / 0.678 [0.469–0.851] | 97.77 [94.40–99.13] / 0.958 [0.915–0.990] | 72.22 [49.13–87.50] / 0.534 [0.179–0.848] | 95.43 [91.55–97.58] / 0.916 [0.860–0.963] |
| Qwen 3.6 35B-A3B | 197 | 175 (88.8) | 98.29 [95.08–99.42] / 95.03 [90.82–97.36] / 0.651 [0.440–0.817] | 98.29 [95.08–99.42] / 0.968 [0.930–1.000] | 54.55 [34.66–73.08] / 0.272 [-0.083–0.606] | 93.40 [89.04–96.10] / 0.880 [0.815–0.937] |
| Qwen 3.8 27B | 197 | 179 (90.9) | 96.65 [92.88–98.45] / 95.58 [91.52–97.74] / 0.549 [0.308–0.744] | 97.21 [93.63–98.80] / 0.948 [0.898–0.989] | 61.11 [38.62–79.69] / 0.376 [-0.022–0.707] | 93.91 [89.66–96.48] / 0.888 [0.827–0.944] |
| Muse Glimmer 30B | 197 | 178 (90.4) | 97.19 [93.59–98.79] / 95.58 [91.52–97.74] / 0.593 [0.357–0.774] | 97.75 [94.37–99.12] / 0.959 [0.916–0.990] | 57.89 [36.28–76.86] / 0.121 [-0.231–0.510] | 93.91 [89.66–96.48] / 0.888 [0.826–0.944] |

**Supplementary Table S4. Parkinson adjudication**

Same layout and definitions as Table S2, on the 193 Parkinson dossiers.

| Reader / model | Attempted | Clear diagnosis, n (%) | Binary certainty<br>PPV (%) / sensitivity (%) / κ | Clear diagnosis<br>Accuracy (%) / κ | Other certainty labels<br>Accuracy (%) / κ | Overall<br>Accuracy (%) / κ |
| --- | --- | --- | --- | --- | --- | --- |
| Reader | 193 | 183 (94.8) | — | — | — | — |
| Gemma 3 27B | 193 | 159 (82.4) | 98.11 [94.60–99.36] / 85.25 [79.38–89.66] / 0.259 [0.084–0.438] | 93.08 [88.04–96.09] / 0.870 [0.798–0.938] | 52.94 [36.74–68.55] / 0.276 [0.096–0.452] | 86.01 [80.41–90.20] / 0.748 [0.669–0.825] |
| Gemma 4 31B | 193 | 182 (94.3) | 96.15 [92.27–98.12] / 95.63 [91.61–97.77] / 0.245 [-0.037–0.502] | 90.11 [84.91–93.65] / 0.819 [0.746–0.889] | 63.64 [35.38–84.83] / 0.241 [NE] | 88.60 [83.34–92.35] / 0.791 [0.714–0.865] |
| Gemma 4 26B-A4B | 193 | 175 (90.7) | 98.29 [95.08–99.42] / 93.99 [89.56–96.61] / 0.464 [0.209–0.685] | 92.57 [87.71–95.61] / 0.858 [0.786–0.922] | 66.67 [43.75–83.72] / 0.368 [-0.067–0.734] | 90.16 [85.14–93.61] / 0.816 [0.739–0.887] |
| Qwen 3.5 27B | 193 | 175 (90.7) | 98.86 [95.93–99.69] / 94.54 [90.23–97.01] / 0.541 [0.279–0.753] | 93.14 [88.40–96.03] / 0.872 [0.805–0.934] | 55.56 [33.72–75.44] / 0.284 [-0.073–0.608] | 89.64 [84.54–93.19] / 0.809 [0.734–0.881] |
| Qwen 3.6 35B-A3B | 193 | 173 (89.6) | 97.11 [93.41–98.76] / 91.80 [86.92–94.97] / 0.284 [0.055–0.497] | 92.49 [87.57–95.56] / 0.860 [0.790–0.925] | 50.00 [29.93–70.07] / 0.091 [-0.159–0.357] | 88.08 [82.75–91.93] / 0.780 [0.702–0.855] |
| Qwen 3.8 27B | 193 | 173 (89.6) | 98.27 [95.03–99.41] / 92.90 [88.23–95.80] / 0.427 [0.174–0.647] | 93.06 [88.27–95.99] / 0.869 [0.800–0.933] | 65.00 [43.29–81.88] / 0.449 [0.122–0.745] | 90.16 [85.14–93.61] / 0.818 [0.746–0.886] |
| Muse Glimmer 30B | 193 | 178 (92.2) | 95.51 [91.38–97.71] / 92.90 [88.23–95.80] / 0.104 [-0.064–0.323] | 89.89 [84.58–93.51] / 0.815 [0.739–0.890] | 66.67 [41.71–84.82] / 0.390 [NE] | 88.08 [82.75–91.93] / 0.782 [0.705–0.859] |

**Supplementary Table S5. Huntington adjudication**

Same layout and definitions as Table S2, on the 172 Huntington dossiers.

| Reader / model | Attempted | Clear diagnosis, n (%) | Binary certainty<br>PPV (%) / sensitivity (%) / κ | Clear diagnosis<br>Accuracy (%) / κ | Other certainty labels<br>Accuracy (%) / κ | Overall<br>Accuracy (%) / κ |
| --- | --- | --- | --- | --- | --- | --- |
| Reader | 172 | 162 (94.2) | — | — | — | — |
| Gemma 3 27B | 172 | 153 (89.0) | 98.69 [95.36–99.64] / 93.21 [88.25–96.17] / 0.515 [0.253–0.725] | 97.39 [93.47–98.98] / 0.943 [0.885–0.986] | 57.89 [36.28–76.86] / 0.244 [0.000–0.542] | 93.02 [88.20–95.96] / 0.850 [0.775–0.922] |
| Gemma 4 31B | 172 | 159 (92.4) | 98.74 [95.53–99.65] / 96.91 [92.98–98.67] / 0.674 [0.395–0.871] | 97.48 [93.71–99.02] / 0.946 [0.891–0.987] | 61.54 [35.52–82.29] / 0.198 [NE] | 94.77 [90.36–97.22] / 0.888 [0.818–0.950] |
| Gemma 4 26B-A4B | 172 | 159 (92.4) | 98.74 [95.53–99.65] / 96.91 [92.98–98.67] / 0.674 [0.389–0.871] | 96.86 [92.85–98.65] / 0.933 [0.872–0.986] | 69.23 [42.37–87.32] / 0.422 [NE] | 94.77 [90.36–97.22] / 0.891 [0.822–0.952] |
| Qwen 3.5 27B | 172 | 160 (93.0) | 98.75 [95.56–99.66] / 97.53 [93.82–99.04] / 0.709 [0.430–0.894] | 96.88 [92.89–98.66] / 0.934 [0.874–0.987] | 66.67 [39.06–86.19] / 0.094 [NE] | 94.77 [90.36–97.22] / 0.890 [0.822–0.951] |
| Qwen 3.6 35B-A3B | 172 | 162 (94.2) | 96.91 [92.98–98.67] / 96.91 [92.98–98.67] / 0.469 [0.126–0.723] | 95.68 [91.35–97.89] / 0.910 [0.844–0.972] | 80.00 [49.02–94.33] / 0.583 [NE] | 94.77 [90.36–97.22] / 0.891 [0.819–0.952] |
| Qwen 3.8 27B | 172 | 159 (92.4) | 98.74 [95.53–99.65] / 96.91 [92.98–98.67] / 0.674 [0.397–0.871] | 96.86 [92.85–98.65] / 0.934 [0.874–0.986] | 69.23 [42.37–87.32] / 0.000 [NE] | 94.77 [90.36–97.22] / 0.889 [0.819–0.950] |
| Muse Glimmer 30B | 172 | 158 (91.9) | 98.10 [94.57–99.35] / 95.68 [91.35–97.89] / 0.553 [0.258–0.781] | 96.20 [91.96–98.25] / 0.919 [0.854–0.973] | 71.43 [45.35–88.28] / 0.477 [NE] | 94.19 [89.63–96.81] / 0.877 [0.807–0.940] |

#### Supplementary Table S6. Complete-pipeline agreement with the reader, four diseases pooled

All 800 validation observations, including rule decisions and every certainty category. Accuracy and Cohen's $\kappa$ use the three diagnostic classes. Sensitivity, specificity, PPV and NPV take the target disease of each task as positive and are pooled over the four tasks. Difference is the accuracy of the configuration minus that of Gemma 4 31B, in percentage points, with a 95% patient-cluster bootstrap interval computed on the same draws. The proportions are given with 95% Wilson score intervals and $\kappa$ with a 95% patient-cluster bootstrap interval. Predictive values describe this sample, in which the eight disease/bucket groups have the same size; they do not estimate predictive values in the candidate population. For accuracy when overturned diagnoses are counted under their original labels, see Table S13.

| Model | Accuracy, % | Cohen's $\kappa$ | Sensitivity, % | Specificity, % | PPV, % | NPV, % | Difference, points |
| --- | --- | --- | --- | --- | --- | --- | --- |
| Gemma 3 27B | 89.8 [87.5–91.7] | 0.816 [0.781–0.851] | 94.5 [91.9–96.4] | 94.2 [91.5–96.1] | 94.3 [91.6–96.2] | 94.4 [91.7–96.3] | −5.25 [−7.13 to −3.50] |
| Gemma 4 31B | 95.0 [93.3–96.3] | 0.909 [0.882–0.934] | 96.5 [94.3–97.9] | 97.0 [94.8–98.3] | 97.0 [94.8–98.3] | 96.5 [94.2–97.9] | Reference |
| Gemma 4 26B-A4B | 94.3 [92.4–95.7] | 0.895 [0.866–0.922] | 96.5 [94.3–97.9] | 96.0 [93.6–97.5] | 96.0 [93.7–97.6] | 96.5 [94.1–97.9] | −0.75 [−2.13 to 0.75] |
| Qwen 3.5 27B | 94.8 [93.0–96.1] | 0.904 [0.876–0.931] | 95.0 [92.5–96.8] | 97.5 [95.4–98.6] | 97.5 [95.4–98.6] | 95.1 [92.5–96.8] | −0.25 [−1.50 to 1.00] |
| Qwen 3.6 35B-A3B | 93.9 [92.0–95.3] | 0.889 [0.859–0.917] | 94.5 [91.9–96.4] | 97.5 [95.4–98.6] | 97.4 [95.4–98.6] | 94.6 [92.0–96.4] | −1.13 [−2.50 to 0.25] |
| Qwen 3.8 27B | 94.5 [92.7–95.9] | 0.900 [0.872–0.926] | 95.8 [93.3–97.3] | 96.7 [94.5–98.1] | 96.7 [94.5–98.1] | 95.8 [93.3–97.3] | −0.50 [−1.63 to 0.50] |
| Muse Glimmer 30B | 93.8 [91.9–95.2] | 0.886 [0.856–0.915] | 93.1 [90.1–95.1] | 97.7 [95.7–98.8] | 97.7 [95.6–98.8] | 93.3 [90.4–95.3] | −1.25 [−2.50 to 0.13] |

#### Supplementary Table S7. Target diagnoses by disease and selection bucket, seven configurations

The measures of main Table 4 for the seven configurations, on the 100 validation observations of each disease/bucket group (A, ICD-10 code; B, keywords without the corresponding code), rule decisions included. Each definition of a case is applied to the model and to the reader alike. PPV, sensitivity and accuracy are given with 95% Wilson score intervals, and F1 with a 95% patient-cluster bootstrap interval. Bold marks the highest estimate in each group and metric, without implying a significant difference. NE: F1 interval not estimable because F1 was undefined in at least one bootstrap replicate. NE*: both bounds of the F1 interval coincide with the estimate, so no interval is given.

**(a) Clear diagnoses.** A case is the target label with the certainty Clear diagnosis. Clear dossiers is the number of dossiers that the model labelled Clear diagnosis, whatever the diagnosis, and Clear target dossiers the number of clear target diagnoses of the reader. Sensitivity with review replaces the model's labels by the reader's on the dossiers that the model did not label clear, which assumes that review gives the reader's labels.

| Disease / bucket | Model | Clear dossiers, n (%) | PPV, % [95% CI] | Sensitivity, % [95% CI] | F1, % [95% CI] | Sensitivity with review, % [95% CI] |
|---|---|---|---|---|---|---|
| **ALS / MND<br>A · ICD-10<br>Clear target dossiers: 64** | Gemma 3 27B | 81 (81.0) | 95.0 [86.3–98.3] | 89.1 [79.1–94.6] | 91.9 [86.2–96.3] | **100.0** [94.3–100.0] |
| | Gemma 4 31B | 93 (93.0) | 98.5 [91.8–99.7] | **100.0** [94.3–100.0] | 99.2 [97.5–100.0] | **100.0** [94.3–100.0] |
| | Gemma 4 26B-A4B | 91 (91.0) | 97.0 [89.6–99.2] | **100.0** [94.3–100.0] | 98.5 [95.9–100.0] | **100.0** [94.3–100.0] |
| | Qwen 3.5 27B | 89 (89.0) | 98.4 [91.7–99.7] | 98.4 [91.7–99.7] | 98.4 [95.9–100.0] | **100.0** [94.3–100.0] |
| | Qwen 3.6 35B-A3B | 89 (89.0) | 98.4 [91.5–99.7] | 96.9 [89.3–99.1] | 97.6 [94.5–100.0] | **100.0** [94.3–100.0] |
| | Qwen 3.8 27B | 92 (92.0) | **100.0** [94.3–100.0] | **100.0** [94.3–100.0] | **100.0** [NE*] | **100.0** [94.3–100.0] |
| | Muse Glimmer 30B | 92 (92.0) | **100.0** [94.3–100.0] | **100.0** [94.3–100.0] | **100.0** [NE*] | **100.0** [94.3–100.0] |
| **ALS / MND<br>B · Keywords only<br>Clear target dossiers: 4** | Gemma 3 27B | 76 (76.0) | **100.0** [34.2–100.0] | 50.0 [15.0–85.0] | 66.7 [NE] | **100.0** [51.0–100.0] |
| | Gemma 4 31B | 94 (94.0) | **100.0** [43.9–100.0] | **75.0** [30.1–95.4] | **85.7** [NE] | **100.0** [51.0–100.0] |
| | Gemma 4 26B-A4B | 87 (87.0) | **100.0** [34.2–100.0] | 50.0 [15.0–85.0] | 66.7 [NE] | **100.0** [51.0–100.0] |
| | Qwen 3.5 27B | 94 (94.0) | **100.0** [34.2–100.0] | 50.0 [15.0–85.0] | 66.7 [NE] | **100.0** [51.0–100.0] |
| | Qwen 3.6 35B-A3B | 91 (91.0) | **100.0** [43.9–100.0] | **75.0** [30.1–95.4] | **85.7** [NE] | **100.0** [51.0–100.0] |
| | Qwen 3.8 27B | 91 (91.0) | **100.0** [43.9–100.0] | **75.0** [30.1–95.4] | **85.7** [NE] | **100.0** [51.0–100.0] |
| | Muse Glimmer 30B | 95 (95.0) | **100.0** [34.2–100.0] | 50.0 [15.0–85.0] | 66.7 [NE] | 75.0 [30.1–95.4] |
| **Multiple sclerosis<br>A · ICD-10<br>Clear target dossiers: 86** | Gemma 3 27B | 84 (84.0) | **100.0** [95.2–100.0] | 89.5 [81.3–94.4] | 94.5 [90.4–97.7] | **100.0** [95.7–100.0] |
| | Gemma 4 31B | 95 (95.0) | 97.7 [92.1–99.4] | **100.0** [95.7–100.0] | 98.9 [97.0–100.0] | **100.0** [95.7–100.0] |
| | Gemma 4 26B-A4B | 94 (94.0) | 98.9 [93.8–99.8] | **100.0** [95.7–100.0] | **99.4** [98.2–100.0] | **100.0** [95.7–100.0] |
| | Qwen 3.5 27B | 93 (93.0) | 98.8 [93.7–99.8] | 98.8 [93.7–99.8] | 98.8 [97.0–100.0] | **100.0** [95.7–100.0] |
| | Qwen 3.6 35B-A3B | 92 (92.0) | 98.8 [93.6–99.8] | 97.7 [91.9–99.4] | 98.2 [95.9–100.0] | **100.0** [95.7–100.0] |
| | Qwen 3.8 27B | 93 (93.0) | 98.8 [93.7–99.8] | 98.8 [93.7–99.8] | 98.8 [97.0–100.0] | **100.0** [95.7–100.0] |
| | Muse Glimmer 30B | 92 (92.0) | **100.0** [95.6–100.0] | 97.7 [91.9–99.4] | 98.8 [97.0–100.0] | **100.0** [95.7–100.0] |

| Disease / bucket | Model | Clear dossiers, n (%) | PPV, % [95% CI] | Sensitivity, % [95% CI] | F1, % [95% CI] | Sensitivity with review, % [95% CI] |
| --- | --- | --- | --- | --- | --- | --- |
| **Multiple sclerosis<br>B · Keywords only<br>Clear target dossiers: 12** | Gemma 3 27B | 80 (80.0) | **100.0** [72.2–100.0] | 83.3 [55.2–95.3] | 90.9 [73.7–100.0] | 91.7 [64.6–98.5] |
| | Gemma 4 31B | 88 (88.0) | **100.0** [74.1–100.0] | 91.7 [64.6–98.5] | 95.7 [83.3–100.0] | 91.7 [64.6–98.5] |
| | Gemma 4 26B-A4B | 83 (83.0) | **100.0** [74.1–100.0] | 91.7 [64.6–98.5] | 95.7 [83.3–100.0] | 91.7 [64.6–98.5] |
| | Qwen 3.5 27B | 88 (88.0) | **100.0** [75.8–100.0] | **100.0** [75.8–100.0] | **100.0** [NE*] | **100.0** [75.8–100.0] |
| | Qwen 3.6 35B-A3B | 85 (85.0) | **100.0** [74.1–100.0] | 91.7 [64.6–98.5] | 95.7 [83.3–100.0] | **100.0** [75.8–100.0] |
| | Qwen 3.8 27B | 88 (88.0) | **100.0** [74.1–100.0] | 91.7 [64.6–98.5] | 95.7 [83.3–100.0] | **100.0** [75.8–100.0] |
| | Muse Glimmer 30B | 88 (88.0) | **100.0** [74.1–100.0] | 91.7 [64.6–98.5] | 95.7 [83.3–100.0] | **100.0** [75.8–100.0] |
| **Parkinson<br>A · ICD-10<br>Clear target dossiers: 87** | Gemma 3 27B | 83 (83.0) | **100.0** [94.8–100.0] | 80.5 [70.9–87.4] | 89.2 [83.5–94.0] | **95.4** [88.8–98.2] |
| | Gemma 4 31B | 94 (94.0) | **100.0** [95.2–100.0] | 87.4 [78.8–92.8] | 93.3 [88.9–96.9] | 92.0 [84.3–96.0] |
| | Gemma 4 26B-A4B | 88 (88.0) | **100.0** [95.2–100.0] | **88.5** [80.1–93.6] | **93.9** [89.7–97.2] | **95.4** [88.8–98.2] |
| | Qwen 3.5 27B | 92 (92.0) | **100.0** [95.1–100.0] | 86.2 [77.4–91.9] | 92.6 [88.1–96.4] | 92.0 [84.3–96.0] |
| | Qwen 3.6 35B-A3B | 87 (87.0) | **100.0** [94.9–100.0] | 82.8 [73.5–89.3] | 90.6 [85.4–94.8] | 94.3 [87.2–97.5] |
| | Qwen 3.8 27B | 89 (89.0) | **100.0** [95.1–100.0] | 86.2 [77.4–91.9] | 92.6 [87.9–96.4] | **95.4** [88.8–98.2] |
| | Muse Glimmer 30B | 91 (91.0) | **100.0** [94.8–100.0] | 80.5 [70.9–87.4] | 89.2 [83.5–93.8] | 88.5 [80.1–93.6] |
| **Parkinson<br>B · Keywords only<br>Clear target dossiers: 20** | Gemma 3 27B | 81 (81.0) | **100.0** [82.4–100.0] | 90.0 [69.9–97.2] | 94.7 [85.7–100.0] | **100.0** [83.9–100.0] |
| | Gemma 4 31B | 93 (93.0) | 95.0 [76.4–99.1] | **95.0** [76.4–99.1] | 95.0 [86.7–100.0] | **100.0** [83.9–100.0] |
| | Gemma 4 26B-A4B | 92 (92.0) | 90.5 [71.1–97.3] | **95.0** [76.4–99.1] | 92.7 [82.4–100.0] | **100.0** [83.9–100.0] |
| | Qwen 3.5 27B | 88 (88.0) | **100.0** [83.2–100.0] | **95.0** [76.4–99.1] | **97.4** [90.9–100.0] | **100.0** [83.9–100.0] |
| | Qwen 3.6 35B-A3B | 91 (91.0) | 90.5 [71.1–97.3] | **95.0** [76.4–99.1] | 92.7 [82.9–100.0] | **100.0** [83.9–100.0] |
| | Qwen 3.8 27B | 89 (89.0) | 95.0 [76.4–99.1] | **95.0** [76.4–99.1] | 95.0 [86.7–100.0] | **100.0** [83.9–100.0] |
| | Muse Glimmer 30B | 92 (92.0) | **100.0** [81.6–100.0] | 85.0 [64.0–94.8] | 91.9 [80.0–100.0] | 90.0 [69.9–97.2] |
| **Huntington<br>A · ICD-10<br>Clear target dossiers: 90** | Gemma 3 27B | 96 (96.0) | 98.9 [93.9–99.8] | 97.8 [92.3–99.4] | 98.3 [96.0–100.0] | **100.0** [95.9–100.0] |
| | Gemma 4 31B | 97 (97.0) | **100.0** [95.9–100.0] | **100.0** [95.9–100.0] | **100.0** [NE*] | **100.0** [95.9–100.0] |
| | Gemma 4 26B-A4B | 97 (97.0) | **100.0** [95.9–100.0] | 98.9 [94.0–99.8] | 99.4 [98.2–100.0] | 98.9 [94.0–99.8] |
| | Qwen 3.5 27B | 97 (97.0) | **100.0** [95.8–100.0] | 97.8 [92.3–99.4] | 98.9 [97.1–100.0] | 97.8 [92.3–99.4] |
| | Qwen 3.6 35B-A3B | 97 (97.0) | **100.0** [95.9–100.0] | 98.9 [94.0–99.8] | 99.4 [98.2–100.0] | 98.9 [94.0–99.8] |
| | Qwen 3.8 27B | 96 (96.0) | **100.0** [95.9–100.0] | 98.9 [94.0–99.8] | 99.4 [98.2–100.0] | **100.0** [95.9–100.0] |

| Disease / bucket | Model | Clear dossiers, n (%) | PPV, % [95% CI] | Sensitivity, % [95% CI] | F1, % [95% CI] | Sensitivity with review, % [95% CI] |
|---|---|---|---|---|---|---|
| | Muse Glimmer 30B | 96 (96.0) | **100.0** [95.9–100.0] | 98.9 [94.0–99.8] | 99.4 [98.2–100.0] | **100.0** [95.9–100.0] |
| **Huntington<br>B · Keywords only<br>Clear target dossiers: 13** | Gemma 3 27B | 81 (81.0) | **100.0** [75.8–100.0] | 92.3 [66.7–98.6] | 96.0 [85.7–100.0] | **100.0** [77.2–100.0] |
| | Gemma 4 31B | 86 (86.0) | **100.0** [77.2–100.0] | **100.0** [77.2–100.0] | **100.0** [NE*] | **100.0** [77.2–100.0] |
| | Gemma 4 26B-A4B | 86 (86.0) | **100.0** [75.8–100.0] | 92.3 [66.7–98.6] | 96.0 [85.7–100.0] | **100.0** [77.2–100.0] |
| | Qwen 3.5 27B | 87 (87.0) | **100.0** [75.8–100.0] | 92.3 [66.7–98.6] | 96.0 [85.7–100.0] | **100.0** [77.2–100.0] |
| | Qwen 3.6 35B-A3B | 89 (89.0) | **100.0** [75.8–100.0] | 92.3 [66.7–98.6] | 96.0 [85.7–100.0] | **100.0** [77.2–100.0] |
| | Qwen 3.8 27B | 87 (87.0) | **100.0** [75.8–100.0] | 92.3 [66.7–98.6] | 96.0 [85.7–100.0] | **100.0** [77.2–100.0] |
| | Muse Glimmer 30B | 86 (86.0) | **100.0** [75.8–100.0] | 92.3 [66.7–98.6] | 96.0 [85.7–100.0] | **100.0** [77.2–100.0] |

**(b) All certainty labels.** A case is the target label whatever the certainty, a diagnosis overturned in favour of an out-of-scope condition not being a case. Target dossiers is the number of observations assigned to the target disease by the reader. Accuracy uses the three diagnostic classes.

| Disease / bucket | Model | Sensitivity, % [95% CI] | PPV, % [95% CI] | Binary F1, % [95% CI] | Three-class accuracy, % [95% CI] |
|---|---|---|---|---|---|
| **ALS / MND<br>A · ICD-10<br>Target dossiers: 67** | Gemma 3 27B | 91.0 [81.8–95.8] | 93.8 [85.2–97.6] | 92.4 [87.2–96.6] | 87.0 [79.0–92.2] |
| | Gemma 4 31B | **100.0** [94.6–100.0] | **100.0** [94.6–100.0] | **100.0** [NE*] | **100.0** [96.3–100.0] |
| | Gemma 4 26B-A4B | 98.5 [92.0–99.7] | 97.1 [89.9–99.2] | 97.8 [95.0–100.0] | 97.0 [91.5–99.0] |
| | Qwen 3.5 27B | 98.5 [92.0–99.7] | **100.0** [94.5–100.0] | 99.2 [97.5–100.0] | 98.0 [93.0–99.4] |
| | Qwen 3.6 35B-A3B | 98.5 [92.0–99.7] | **100.0** [94.5–100.0] | 99.2 [97.5–100.0] | 99.0 [94.6–99.8] |
| | Qwen 3.8 27B | **100.0** [94.6–100.0] | **100.0** [94.6–100.0] | **100.0** [NE*] | **100.0** [96.3–100.0] |
| | Muse Glimmer 30B | 97.0 [89.8–99.2] | **100.0** [94.4–100.0] | 98.5 [96.0–100.0] | 98.0 [93.0–99.4] |
| **ALS / MND<br>B · Keywords only<br>Target dossiers: 6** | Gemma 3 27B | 66.7 [30.0–90.3] | **100.0** [51.0–100.0] | 80.0 [33.3–100.0] | 88.0 [80.2–93.0] |
| | Gemma 4 31B | 83.3 [43.6–97.0] | **100.0** [56.6–100.0] | 90.9 [57.1–100.0] | **99.0** [94.6–99.8] |
| | Gemma 4 26B-A4B | **100.0** [61.0–100.0] | **100.0** [61.0–100.0] | **100.0** [NE*] | 98.0 [93.0–99.4] |
| | Qwen 3.5 27B | 66.7 [30.0–90.3] | **100.0** [51.0–100.0] | 80.0 [40.0–100.0] | 98.0 [93.0–99.4] |
| | Qwen 3.6 35B-A3B | 83.3 [43.6–97.0] | **100.0** [56.6–100.0] | 90.9 [57.1–100.0] | 97.0 [91.5–99.0] |
| | Qwen 3.8 27B | 83.3 [43.6–97.0] | 71.4 [35.9–91.8] | 76.9 [40.0–100.0] | 96.0 [90.2–98.4] |
| | Muse Glimmer 30B | 50.0 [18.8–81.2] | **100.0** [43.9–100.0] | 66.7 [0.0–100.0] | 97.0 [91.5–99.0] |
| **Multiple sclerosis<br>A · ICD-10<br>Target dossiers: 90** | Gemma 3 27B | 95.6 [89.1–98.3] | 97.7 [92.1–99.4] | 96.6 [93.7–98.9] | 94.0 [87.5–97.2] |
| | Gemma 4 31B | **98.9** [94.0–99.8] | **98.9** [94.0–99.8] | **98.9** [97.2–100.0] | **98.0** [93.0–99.4] |

| Disease / bucket | Model | Sensitivity, % [95% CI] | PPV, % [95% CI] | Binary F1, % [95% CI] | Three-class accuracy, % [95% CI] |
| --- | --- | --- | --- | --- | --- |
| | Gemma 4 26B-A4B | 96.7 [90.7–98.9] | 97.8 [92.2–99.4] | 97.2 [94.4–99.4] | 95.0 [88.8–97.8] |
| | Qwen 3.5 27B | **98.9** [94.0–99.8] | **98.9** [94.0–99.8] | **98.9** [97.2–100.0] | **98.0** [93.0–99.4] |
| | Qwen 3.6 35B-A3B | 96.7 [90.7–98.9] | 98.9 [93.8–99.8] | 97.8 [95.3–99.5] | 95.0 [88.8–97.8] |
| | Qwen 3.8 27B | 97.8 [92.3–99.4] | 97.8 [92.3–99.4] | 97.8 [95.4–99.5] | 96.0 [90.2–98.4] |
| | Muse Glimmer 30B | 97.8 [92.3–99.4] | 98.9 [93.9–99.8] | 98.3 [96.1–100.0] | 96.0 [90.2–98.4] |
| **Multiple sclerosis<br>B · Keywords only<br>Target dossiers: 18** | Gemma 3 27B | **94.4** [74.2–99.0] | 68.0 [48.4–82.8] | 79.1 [63.2–90.9] | 88.0 [80.2–93.0] |
| | Gemma 4 31B | **94.4** [74.2–99.0] | 81.0 [60.0–92.3] | **87.2** [73.7–97.1] | **94.0** [87.5–97.2] |
| | Gemma 4 26B-A4B | **94.4** [74.2–99.0] | 77.3 [56.6–89.9] | 85.0 [70.6–95.2] | 92.0 [85.0–95.9] |
| | Qwen 3.5 27B | **94.4** [74.2–99.0] | 81.0 [60.0–92.3] | **87.2** [73.3–97.1] | 93.0 [86.3–96.6] |
| | Qwen 3.6 35B-A3B | 83.3 [60.8–94.2] | 78.9 [56.7–91.5] | 81.1 [64.3–92.9] | 92.0 [85.0–95.9] |
| | Qwen 3.8 27B | 83.3 [60.8–94.2] | **83.3** [60.8–94.2] | 83.3 [66.7–94.4] | 92.0 [85.0–95.9] |
| | Muse Glimmer 30B | 88.9 [67.2–96.9] | 80.0 [58.4–91.9] | 84.2 [69.0–94.7] | 92.0 [85.0–95.9] |
| **Parkinson<br>A · ICD-10<br>Target dossiers: 88** | Gemma 3 27B | 89.8 [81.7–94.5] | **100.0** [95.4–100.0] | 94.6 [90.7–97.7] | 90.0 [82.6–94.5] |
| | Gemma 4 31B | 88.6 [80.3–93.7] | **100.0** [95.3–100.0] | 94.0 [89.8–97.2] | 90.0 [82.6–94.5] |
| | Gemma 4 26B-A4B | **92.0** [84.5–96.1] | **100.0** [95.5–100.0] | **95.9** [92.4–98.8] | **93.0** [86.3–96.6] |
| | Qwen 3.5 27B | 87.5 [79.0–92.9] | **100.0** [95.2–100.0] | 93.3 [89.2–97.0] | 89.0 [81.4–93.7] |
| | Qwen 3.6 35B-A3B | 87.5 [79.0–92.9] | **100.0** [95.2–100.0] | 93.3 [89.0–96.9] | 88.0 [80.2–93.0] |
| | Qwen 3.8 27B | 89.8 [81.7–94.5] | **100.0** [95.4–100.0] | 94.6 [90.8–97.7] | 91.0 [83.8–95.2] |
| | Muse Glimmer 30B | 85.2 [76.3–91.2] | **100.0** [95.1–100.0] | 92.0 [87.2–95.9] | 87.0 [79.0–92.2] |
| **Parkinson<br>B · Keywords only<br>Target dossiers: 24** | Gemma 3 27B | **100.0** [86.2–100.0] | 92.3 [75.9–97.9] | **96.0** [88.9–100.0] | 83.0 [74.5–89.1] |
| | Gemma 4 31B | 95.8 [79.8–99.3] | 92.0 [75.0–97.8] | 93.9 [85.7–100.0] | 88.0 [80.2–93.0] |
| | Gemma 4 26B-A4B | **100.0** [86.2–100.0] | 85.7 [68.5–94.3] | 92.3 [83.3–98.4] | 88.0 [80.2–93.0] |
| | Qwen 3.5 27B | 91.7 [74.2–97.7] | 91.7 [74.2–97.7] | 91.7 [81.8–98.2] | **91.0** [83.8–95.2] |
| | Qwen 3.6 35B-A3B | **100.0** [86.2–100.0] | 88.9 [71.9–96.1] | 94.1 [86.4–100.0] | 89.0 [81.4–93.7] |
| | Qwen 3.8 27B | 91.7 [74.2–97.7] | 91.7 [74.2–97.7] | 91.7 [82.4–98.2] | 90.0 [82.6–94.5] |
| | Muse Glimmer 30B | 83.3 [64.1–93.3] | **100.0** [83.9–100.0] | 90.9 [80.8–98.0] | 90.0 [82.6–94.5] |
| | Gemma 3 27B | **100.0** [96.0–100.0] | **100.0** [96.0–100.0] | **100.0** [NE*] | **100.0** [96.3–100.0] |

| Disease / bucket | Model | Sensitivity, % [95% CI] | PPV, % [95% CI] | Binary F1, % [95% CI] | Three-class accuracy, % [95% CI] |
| --- | --- | --- | --- | --- | --- |
| **Huntington<br>A · ICD-10<br>Target dossiers: 92** | Gemma 4 31B | **100.0**<br>[96.0–100.0] | **100.0**<br>[96.0–100.0] | **100.0**<br>[NE*] | **100.0**<br>[96.3–100.0] |
| | Gemma 4 26B-A4B | 98.9<br>[94.1–99.8] | **100.0**<br>[95.9–100.0] | 99.5<br>[98.3–100.0] | 99.0<br>[94.6–99.8] |
| | Qwen 3.5 27B | 97.8<br>[92.4–99.4] | **100.0**<br>[95.9–100.0] | 98.9<br>[97.1–100.0] | 98.0<br>[93.0–99.4] |
| | Qwen 3.6 35B-A3B | 98.9<br>[94.1–99.8] | **100.0**<br>[95.9–100.0] | 99.5<br>[98.3–100.0] | 99.0<br>[94.6–99.8] |
| | Qwen 3.8 27B | **100.0**<br>[96.0–100.0] | **100.0**<br>[96.0–100.0] | **100.0**<br>[NE*] | **100.0**<br>[96.3–100.0] |
| | Muse Glimmer 30B | **100.0**<br>[96.0–100.0] | **100.0**<br>[96.0–100.0] | **100.0**<br>[NE*] | **100.0**<br>[96.3–100.0] |
| **Huntington<br>B · Keywords only<br>Target dossiers: 18** | Gemma 3 27B | **100.0**<br>[82.4–100.0] | 72.0<br>[52.4–85.7] | 83.7<br>[70.0–94.3] | 88.0<br>[80.2–93.0] |
| | Gemma 4 31B | **100.0**<br>[82.4–100.0] | 78.3<br>[58.1–90.3] | 87.8<br>[75.0–97.3] | 91.0<br>[83.8–95.2] |
| | Gemma 4 26B-A4B | 94.4<br>[74.2–99.0] | 85.0<br>[64.0–94.8] | 89.5<br>[76.9–97.8] | 92.0<br>[85.0–95.9] |
| | Qwen 3.5 27B | **100.0**<br>[82.4–100.0] | 85.7<br>[65.4–95.0] | **92.3**<br>[81.5–100.0] | **93.0**<br>[86.3–96.6] |
| | Qwen 3.6 35B-A3B | 88.9<br>[67.2–96.9] | **88.9**<br>[67.2–96.9] | 88.9<br>[75.0–97.7] | 92.0<br>[85.0–95.9] |
| | Qwen 3.8 27B | **100.0**<br>[82.4–100.0] | 81.8<br>[61.5–92.7] | 90.0<br>[78.3–97.9] | 91.0<br>[83.8–95.2] |
| | Muse Glimmer 30B | 88.9<br>[67.2–96.9] | 80.0<br>[58.4–91.9] | 84.2<br>[69.2–95.0] | 90.0<br>[82.6–94.5] |

**Supplementary Table S8. Comparison of configurations on the eight groups pooled, clear target diagnoses**

All 800 validation observations pooled, with the clear diagnoses of main Table 4 as cases; the reader gave 376 clear target diagnoses. Sensitivity with review replaces the model's labels by the reader's on the dossiers that the model did not label clear, which assumes that review gives the reader's labels. Because the eight groups have the same size by design, these values compare configurations on identical dossiers and do not estimate performance in the candidate population. Each cell gives the value with its 95% interval, a Wilson score interval for PPV and the two sensitivities and a patient-cluster bootstrap interval for F1, and, on the second line, its difference from Gemma 4 31B in percentage points, computed on the same bootstrap draws, with the pointwise 95% interval and the interval adjusted for the six comparisons (Bonferroni). A difference can be smaller than the precision shown for the values.

| Model | Clear dossiers, n (%) | PPV, % | Sensitivity, % | F1, % | Sensitivity with review, % |
| --- | --- | --- | --- | --- | --- |
| Gemma 3 27B | 662 (82.8)<br>Δ −9.75 [−12.00 to −7.50; adj. −12.88 to −6.88] | 98.8 [97.0–99.5]<br>Δ −0.09 [−1.50 to 1.28; adj. −2.08 to 1.80] | 88.8 [85.2–91.6]<br>Δ −7.45 [−10.24 to −4.83; adj. −11.28 to −4.00] | 93.6 [91.7–95.3]<br>Δ −4.02 [−5.73 to −2.42; adj. −6.42 to −1.97] | 98.7 [96.9–99.4]<br>Δ +0.80 [0.00 to 1.84; adj. 0.00 to 2.28] |
| Gemma 4 31B | 740 (92.5)<br>Reference | 98.9 [97.2–99.6]<br>Reference | 96.3 [93.8–97.8]<br>Reference | 97.6 [96.4–98.6]<br>Reference | 97.9 [95.9–98.9]<br>Reference |
| Gemma 4 26B-A4B | 718 (89.8)<br>Δ −2.75 [−4.38 to −1.25; adj. −4.88 to −0.63] | 98.6 [96.8–99.4]<br>Δ −0.28 [−1.29 to 0.56; adj. −1.61 to 0.86] | 95.7 [93.2–97.4]<br>Δ −0.53 [−2.18 to 1.07; adj. −2.74 to 1.61] | 97.2 [95.9–98.3]<br>Δ −0.41 [−1.37 to 0.53; adj. −1.75 to 0.85] | 98.4 [96.6–99.3]<br>Δ +0.53 [−0.77 to 1.87; adj. −1.08 to 2.39] |
| Qwen 3.5 27B | 728 (91.0)<br>Δ −1.50 [−2.88 to −0.13; adj. −3.38 to 0.25] | 99.4 [98.0–99.8]<br>Δ +0.53 [−0.02 to 1.37; adj. −0.03 to 1.69] | 94.7 [91.9–96.5]<br>Δ −1.60 [−3.17 to −0.26; adj. −3.66 to 0.27] | 97.0 [95.7–98.1]<br>Δ −0.57 [−1.42 to 0.25; adj. −1.72 to 0.54] | 97.6 [95.5–98.7]<br>Δ −0.27 [−1.38 to 0.82; adj. −1.87 to 1.32] |
| Qwen 3.6 35B-A3B | 721 (90.1)<br>Δ −2.38 [−3.88 to −1.00; adj. −4.50 to −0.50] | 98.9 [97.1–99.6]<br>Δ −0.03 [−0.84 to 0.79; adj. −1.14 to 1.08] | 93.6 [90.7–95.7]<br>Δ −2.66 [−4.38 to −1.10; adj. −5.00 to −0.79] | 96.2 [94.7–97.4]<br>Δ −1.40 [−2.39 to −0.55; adj. −2.75 to −0.28] | 98.4 [96.6–99.3]<br>Δ +0.53 [−0.82 to 2.12; adj. −1.33 to 2.63] |
| Qwen 3.8 27B | 725 (90.6)<br>Δ −1.88 [−3.25 to −0.50; adj. −3.88 to −0.13] | 99.4 [98.0–99.8]<br>Δ +0.54 [−0.01 to 1.38; adj. −0.02 to 1.82] | 95.2 [92.6–97.0]<br>Δ −1.06 [−2.17 to −0.26; adj. −2.64 to 0.00] | 97.3 [96.0–98.4]<br>Δ −0.29 [−0.98 to 0.38; adj. −1.23 to 0.54] | 98.9 [97.3–99.6]<br>Δ +1.06 [0.26 to 2.17; adj. 0.00 to 2.72] |
| Muse Glimmer 30B | 732 (91.5)<br>Δ −1.00 [−2.50 to 0.50; adj. −3.13 to 1.00] | 100.0 [98.9–100.0]<br>Δ +1.09 [0.27 to 2.26; adj. 0.00 to 2.77] | 92.8 [89.8–95.0]<br>Δ −3.46 [−5.26 to −1.83; adj. −5.84 to −1.34] | 96.3 [94.9–97.5]<br>Δ −1.30 [−2.39 to −0.23; adj. −2.73 to 0.10] | 96.5 [94.2–98.0]<br>Δ −1.33 [−2.90 to 0.25; adj. −3.57 to 0.77] |

#### Supplementary Table S9. Disagreement with the reader according to the model's certainty label

All 800 validation observations of main Table 3, rule decisions included; these are the values of main Figure 2. Disagreement is the share of observations on which the three-class diagnosis of the configuration differs from the reader's, given with its 95% Wilson score interval. Ratio is the disagreement among the observations not labelled clear divided by the disagreement among those labelled clear, and Excess their difference in percentage points; both are computed in each bootstrap replicate and given with 95% patient-cluster bootstrap intervals. The last column gives the number of disagreements found among the observations not labelled clear, out of all disagreements of the configuration. A disagreement with the single reader is not an adjudicated error.

| Model | Clear, n | Not clear, n (%) | Disagreement, clear, % [95% CI] | Disagreement, not clear, % [95% CI] | Ratio [95% CI] | Excess, points [95% CI] | Disagreements among not clear, n/N (%) |
|---|---|---|---|---|---|---|---|
| Gemma 3 27B | 662 | 138 (17.3) | 3.17 [2.08–4.80] | 44.20 [36.19–52.53] | 13.9 [9.2–23.7] | 41.0 [32.8–49.2] | 61/82 (74.4) |
| Gemma 4 31B | 740 | 60 (7.5) | 3.38 [2.30–4.94] | 25.00 [15.78–37.23] | 7.4 [4.0–13.1] | 21.6 [10.9–33.1] | 15/40 (37.5) |
| Gemma 4 26B-A4B | 718 | 82 (10.3) | 3.20 [2.14–4.76] | 28.05 [19.48–38.59] | 8.8 [5.1–15.0] | 24.8 [15.0–34.7] | 23/46 (50.0) |
| Qwen 3.5 27B | 728 | 72 (9.0) | 2.88 [1.89–4.37] | 29.17 [19.94–40.51] | 10.1 [5.8–18.2] | 26.3 [15.9–37.5] | 21/42 (50.0) |
| Qwen 3.6 35B-A3B | 721 | 79 (9.9) | 3.19 [2.13–4.74] | 32.91 [23.55–43.85] | 10.3 [6.4–17.4] | 29.7 [19.8–40.4] | 26/49 (53.1) |
| Qwen 3.8 27B | 725 | 75 (9.4) | 3.03 [2.01–4.55] | 29.33 [20.24–40.44] | 9.7 [5.7–17.1] | 26.3 [16.2–37.0] | 22/44 (50.0) |
| Muse Glimmer 30B | 732 | 68 (8.5) | 3.96 [2.77–5.63] | 30.88 [21.17–42.64] | 7.8 [4.7–12.9] | 26.9 [16.2–38.1] | 21/50 (42.0) |

#### Supplementary Table S10. LLM-adjudicated dossiers: agreement by certainty label

Agreement on the 738 dossiers with a completed LLM output from every configuration, without the 62 rule decisions: the accuracies overall and by certainty label of main Table 3, restricted to these dossiers, with Cohen's κ and the agreement on the certainty label. This isolates the adjudication of the model from the retrieval of excerpts.

**(a) Each model's own certainty label.** The reader and all seven models are described on the same 738 dossiers (Attempted). Clear diagnosis coverage is expressed as n (% of 738). Binary certainty reports positive predictive value (PPV, %) [95% CI] / sensitivity (%) [95% CI] / Cohen's κ [95% CI] for the secondary label, Clear diagnosis versus the six other certainty categories combined, across all 738 dossiers and with the reader as reference. PPV is the proportion of dossiers labelled Clear diagnosis by the model that are also labelled Clear diagnosis by the reader; sensitivity is the proportion of the reader's Clear diagnosis dossiers also labelled clear by the model. A constant clear label would have a PPV of 93.0% against this reader, because clear dossiers are common. The three diagnostic columns report accuracy (%) [95% CI] / Cohen's κ [95% CI] on the three diagnostic classes, against the reader. Conditional columns use the certainty labels of the model named in the row: its own Clear diagnosis outputs or its six other certainty categories (n = 738 minus the Clear diagnosis count). Overall uses all 738 dossiers. Accuracy and κ use the same observations within each cell. Intervals are Wilson score intervals for PPV, sensitivity and accuracy, and patient-cluster bootstrap intervals for κ. Model certainty labels use the source-note-count rule, under which 29–122 LLM outputs originally labelled Uninformative notes became clear, depending on the model (Table S12); reader labels are as recorded. —: not applicable, the reader being the reference.

| Reader / model | Attempted | Clear diagnosis, n (%) | Binary certainty<br>PPV (%) / sensitivity (%) / κ | Clear diagnosis<br>Accuracy (%) / κ | Other certainty labels<br>Accuracy (%) / κ | Overall<br>Accuracy (%) / κ |
| --- | ---: | ---: | ---: | ---: | ---: | ---: |
| Reader | 738 | 686 (93.0) | — | — | — | — |
| Gemma 3 27B | 738 | 608 (82.4) | 98.03 [96.58–98.87] / 86.88 [84.15–89.20] / 0.377 [0.281–0.466] | 96.55 [94.78–97.73] / 0.935 [0.909–0.961] | 53.08 [44.53–61.44] / 0.260 [0.145–0.374] | 88.89 [86.42–90.96] / 0.799 [0.760–0.836] |
| Gemma 4 31B | 738 | 686 (93.0) | 96.50 [94.85–97.64] / 96.50 [94.85–97.64] / 0.503 [0.373–0.620] | 96.36 [94.68–97.52] / 0.933 [0.908–0.956] | 71.15 [57.73–81.67] / 0.476 [0.244–0.688] | 94.58 [92.70–95.99] / 0.900 [0.870–0.928] |
| Gemma 4 26B-A4B | 738 | 664 (90.0) | 97.44 [95.94–98.40] / 94.31 [92.32–95.81] / 0.515 [0.399–0.619] | 96.54 [94.86–97.68] / 0.935 [0.909–0.958] | 68.92 [57.66–78.31] / 0.510 [0.350–0.659] | 93.77 [91.79–95.29] / 0.885 [0.854–0.915] |
| Qwen 3.5 27B | 738 | 674 (91.3) | 97.63 [96.18–98.53] / 95.92 [94.16–97.16] / 0.589 [0.474–0.694] | 96.88 [95.28–97.95] / 0.942 [0.918–0.964] | 67.19 [55.00–77.43] / 0.449 [0.260–0.629] | 94.31 [92.40–95.76] / 0.896 [0.865–0.925] |
| Qwen 3.6 35B-A3B | 738 | 667 (90.4) | 96.70 [95.06–97.81] / 94.02 [91.99–95.56] / 0.442 [0.326–0.551] | 96.55 [94.88–97.69] / 0.936 [0.910–0.959] | 63.38 [51.76–73.63] / 0.398 [0.216–0.568] | 93.36 [91.33–94.94] / 0.878 [0.847–0.909] |
| Qwen 3.8 27B | 738 | 671 (90.9) | 97.17 [95.62–98.18] / 95.04 [93.15–96.43] / 0.516 [0.398–0.624] | 96.72 [95.09–97.82] / 0.939 [0.914–0.962] | 67.16 [55.26–77.21] / 0.444 [0.249–0.629] | 94.04 [92.09–95.53] / 0.890 [0.860–0.919] |
| Muse Glimmer 30B | 738 | 678 (91.9) | 96.46 [94.79–97.61] / 95.34 [93.49–96.68] / 0.459 [0.334–0.575] | 95.72 [93.92–97.01] / 0.921 [0.893–0.948] | 65.00 [52.36–75.83] / 0.374 [0.159–0.573] | 93.22 [91.18–94.82] / 0.876 [0.843–0.908] |

**(b) The reader's certainty label.** The same 738 dossiers are split by the reader's certainty label: Clear diagnosis (686 dossiers) or one of the six other labels (52 dossiers). The two subsets are the same for every model, unlike the conditional columns of part (a), which use each model's own label. Accuracy (%) with its 95% Wilson score interval and Cohen's $\kappa$ with its 95% patient-cluster bootstrap interval, against the reader.

| Model | Reader: Clear diagnosis (n = 686)<br>Accuracy (%) / $\kappa$ | Reader: other labels (n = 52)<br>Accuracy (%) / $\kappa$ |
| --- | --- | --- |
| Gemma 3 27B | 89.80 [87.30–91.84] /<br>0.813 [0.775–0.850] | 76.92 [63.87–86.28] /<br>0.618 [0.417–0.796] |
| Gemma 4 31B | 95.19 [93.32–96.55] /<br>0.910 [0.881–0.937] | 86.54 [74.73–93.32] /<br>0.780 [0.616–0.923] |
| Gemma 4 26B-A4B | 94.61 [92.65–96.06] /<br>0.899 [0.869–0.928] | 82.69 [70.27–90.62] /<br>0.720 [0.543–0.872] |
| Qwen 3.5 27B | 95.34 [93.49–96.68] /<br>0.913 [0.884–0.940] | 80.77 [68.10–89.20] /<br>0.688 [0.511–0.851] |
| Qwen 3.6 35B-A3B | 94.61 [92.65–96.06] /<br>0.900 [0.870–0.929] | 76.92 [63.87–86.28] /<br>0.631 [0.437–0.801] |
| Qwen 3.8 27B | 95.19 [93.32–96.55] /<br>0.910 [0.881–0.937] | 78.85 [65.97–87.76] /<br>0.660 [0.470–0.824] |
| Muse Glimmer 30B | 95.19 [93.32–96.55] /<br>0.910 [0.880–0.937] | 67.31 [53.76–78.48] /<br>0.495 [0.301–0.682] |

##### Supplementary Table S11. Complete-pipeline certainty after the note-count rule

All 800 observations, including the 62 no-excerpt decisions, whose certainty is set by the rule: 54 are Clear diagnosis and 8 Uninformative notes. Definitions are those of the Binary certainty column of Table S10a: Clear diagnosis is positive, the reader is the reference, and PPV and sensitivity are given with 95% Wilson score intervals and $\kappa$ with a 95% patient-cluster bootstrap interval. In Table S10a, we keep only the 738 LLM dossiers; the two populations should not be mixed when comparing rates or $\kappa$.

| Reader / model | n | Clear diagnosis, n (%) | PPV, % [95% CI] | Sensitivity, % [95% CI] | $\kappa$ [95% CI] |
|---|---|---|---|---|---|
| Reader | 800 | 740 (92.5) | — | — | — |
| Gemma 3 27B | 800 | 662 (82.8) | 97.73 [96.30–98.62] | 87.43 [84.85–89.63] | 0.391 [0.302–0.478] |
| Gemma 4 31B | 800 | 740 (92.5) | 96.35 [94.74–97.48] | 96.35 [94.74–97.48] | 0.514 [0.396–0.621] |
| Gemma 4 26B-A4B | 800 | 718 (89.8) | 97.21 [95.74–98.19] | 94.32 [92.42–95.77] | 0.522 [0.415–0.622] |
| Qwen 3.5 27B | 800 | 728 (91.0) | 97.39 [95.96–98.32] | 95.81 [94.12–97.03] | 0.587 [0.477–0.686] |
| Qwen 3.6 35B-A3B | 800 | 721 (90.1) | 96.53 [94.93–97.64] | 94.05 [92.11–95.54] | 0.457 [0.345–0.559] |
| Qwen 3.8 27B | 800 | 725 (90.6) | 96.97 [95.45–97.99] | 95.00 [93.18–96.35] | 0.523 [0.415–0.624] |
| Muse Glimmer 30B | 800 | 732 (91.5) | 96.31 [94.69–97.45] | 95.27 [93.49–96.58] | 0.474 [0.359–0.577] |

##### Supplementary Table S12. Note-count rule: audit and original-label sensitivity

The rule sets the certainty of no-excerpt decisions and of LLM outputs originally labelled Uninformative notes: Uninformative notes for at most three source notes, Clear diagnosis for more than three. The first two columns count the rows concerned. The last two columns compare, on the same 738 LLM dossiers, the model's original certainty labels with its labels after the rule: Clear diagnosis count (%) and binary-certainty $\kappa$ against the reader [95% patient-cluster bootstrap CI]. The rule changes no diagnosis; across the seven configurations, 4 LLM outputs labelled Uninformative notes carried a diagnosis other than No diagnostic evidence. Reader labels are unchanged.

| Model | No-excerpt decisions → clear / uninformative | LLM uninformative → clear / retained | Original labels Clear, n (%) | Original labels $\kappa$ [95% CI] | After the rule Clear, n (%) | After the rule $\kappa$ [95% CI] |
|---|---|---|---|---|---|---|
| Gemma 3 27B | 54 / 8 | 51 / 4 | 557 (75.5) | 0.282 [0.205–0.355] | 608 (82.4) | 0.377 [0.281–0.466] |
| Gemma 4 31B | 54 / 8 | 35 / 3 | 651 (88.2) | 0.361 [0.247–0.465] | 686 (93.0) | 0.503 [0.373–0.620] |
| Gemma 4 26B-A4B | 54 / 8 | 54 / 2 | 610 (82.7) | 0.333 [0.239–0.420] | 664 (90.0) | 0.515 [0.399–0.619] |
| Qwen 3.5 27B | 54 / 8 | 29 / 1 | 645 (87.4) | 0.462 [0.355–0.563] | 674 (91.3) | 0.589 [0.474–0.694] |
| Qwen 3.6 35B-A3B | 54 / 8 | 86 / 4 | 581 (78.7) | 0.213 [0.135–0.292] | 667 (90.4) | 0.442 [0.326–0.551] |
| Qwen 3.8 27B | 54 / 8 | 57 / 4 | 614 (83.2) | 0.331 [0.236–0.417] | 671 (90.9) | 0.516 [0.398–0.624] |
| Muse Glimmer 30B | 54 / 8 | 122 / 7 | 556 (75.3) | 0.194 [0.121–0.264] | 678 (91.9) | 0.459 [0.334–0.575] |

**Supplementary Table S13. Sensitivity to the convention for overturned diagnoses**

In the primary analysis, an observation labelled Diagnosis overturned, final out of scope, is counted as no diagnostic evidence, for the reader and for the models. In the label-only analysis, it is counted under its reported diagnostic label. The reader used this certainty label for 9 of the 800 observations. Three-class accuracy (%) against the reader [95% Wilson score CI] with the rank of the configuration among the seven in parentheses. The last two columns give the pooled sensitivity of clear target diagnoses (Table S8) for two references: the reader's clear target diagnoses, as in main Table 4, and every dossier that the reader assigned to the target disease, whatever the reader's certainty, each with its 95% Wilson score interval. The convention for overturned diagnoses does not affect the first of these two columns.

| Model | LLM dossiers (n = 738)<br>Primary | LLM dossiers<br>Label-only | Complete pipeline (n = 800)<br>Primary | Complete pipeline<br>Label-only | Clear diagnoses, sensitivity<br>Reader: clear target | Clear diagnoses, sensitivity<br>Reader: target, any certainty |
| --- | --- | --- | --- | --- | --- | --- |
| Gemma 3 27B | 88.89 [86.42–90.96] (7) | 88.62 [86.12–90.71] (7) | 89.75 [87.45–91.67] (7) | 89.50 [87.18–91.44] (7) | 88.83 [85.25–91.63] (7) | 83.37 [79.43–86.69] (7) |
| Gemma 4 31B | 94.58 [92.70–95.99] (1) | 93.90 [91.94–95.41] (2) | 95.00 [93.26–96.31] (1) | 94.38 [92.56–95.77] (2) | 96.28 [93.85–97.77] (1) | 90.57 [87.32–93.05] (1) |
| Gemma 4 26B-A4B | 93.77 [91.79–95.29] (4) | 92.14 [89.97–93.87] (6) | 94.25 [92.42–95.66] (4) | 92.75 [90.74–94.35] (6) | 95.74 [93.20–97.36] (2) | 89.83 [86.49–92.41] (2) |
| Qwen 3.5 27B | 94.31 [92.40–95.76] (2) | 94.04 [92.09–95.53] (1) | 94.75 [92.98–96.09] (2) | 94.50 [92.70–95.88] (1) | 94.68 [91.93–96.53] (4) | 88.83 [85.38–91.55] (4) |
| Qwen 3.6 35B-A3B | 93.36 [91.33–94.94] (5) | 92.95 [90.88–94.59] (4) | 93.88 [91.99–95.34] (5) | 93.50 [91.58–95.01] (4) | 93.62 [90.68–95.67] (5) | 88.09 [84.56–90.90] (5) |
| Qwen 3.8 27B | 94.04 [92.09–95.53] (3) | 93.50 [91.48–95.06] (3) | 94.50 [92.70–95.88] (3) | 94.00 [92.13–95.44] (3) | 95.21 [92.56–96.95] (3) | 89.08 [85.66–91.77] (3) |
| Muse Glimmer 30B | 93.22 [91.18–94.82] (6) | 92.55 [90.42–94.23] (5) | 93.75 [91.85–95.23] (6) | 93.13 [91.16–94.68] (5) | 92.82 [89.75–95.02] (6) | 86.60 [82.93–89.58] (6) |

**Supplementary Table S14. Three-class confusion counts, complete pipeline**

Counts over the 800 validation observations, rule decisions included, with the classes of the primary analysis. In each column heading, the first class is the reader's and the second the model's: T, target disease; O, other in-scope condition; N, no diagnostic evidence.

| Model | T→T | T→O | T→N | O→T | O→O | O→N | N→T | N→O | N→N |
| --- | --- | --- | --- | --- | --- | --- | --- | --- | --- |
| Gemma 3 27B | 381 | 14 | 8 | 12 | 22 | 4 | 11 | 33 | 315 |
| Gemma 4 31B | 389 | 10 | 4 | 3 | 30 | 5 | 9 | 9 | 341 |
| Gemma 4 26B-A4B | 389 | 11 | 3 | 6 | 28 | 4 | 10 | 12 | 337 |
| Qwen 3.5 27B | 383 | 13 | 7 | 5 | 29 | 4 | 5 | 8 | 346 |
| Qwen 3.6 35B-A3B | 381 | 12 | 10 | 3 | 29 | 6 | 7 | 11 | 341 |
| Qwen 3.8 27B | 386 | 11 | 6 | 5 | 28 | 5 | 8 | 9 | 342 |
| Muse Glimmer 30B | 375 | 14 | 14 | 4 | 26 | 8 | 5 | 5 | 349 |

#### Supplementary Table S15. Certainty labels of the reader and of Gemma 4 31B

Cross-tabulation on the 738 LLM-adjudicated dossiers. Rows are the reader's labels and columns the labels of Gemma 4 31B after the note-count rule.

| Reader \ model | Clear diagnosis | Uninformative notes | Diagnosis overturned, final out of scope | Diagnosis overturned, final within scope | Under investigation, unconfirmed | Raised, unconfirmed | Difficult diagnosis | Total |
| --- | ---: | ---: | ---: | ---: | ---: | ---: | ---: | ---: |
| Clear diagnosis | 662 | 3 | 7 | 0 | 10 | 2 | 2 | 686 |
| Uninformative notes | 2 | 0 | 0 | 0 | 0 | 0 | 0 | 2 |
| Diagnosis overturned, final out of scope | 6 | 0 | 2 | 0 | 1 | 0 | 0 | 9 |
| Diagnosis overturned, final within scope | 0 | 0 | 0 | 1 | 0 | 0 | 0 | 1 |
| Under investigation, unconfirmed | 11 | 0 | 0 | 0 | 10 | 0 | 0 | 21 |
| Raised, unconfirmed | 1 | 0 | 0 | 0 | 6 | 2 | 0 | 9 |
| Difficult diagnosis | 4 | 0 | 0 | 0 | 3 | 1 | 2 | 10 |
| Total | 686 | 3 | 9 | 1 | 30 | 5 | 4 | 738 |

#### Supplementary Table S16. Reader annotations by disease and selection bucket

The three classes are those of the primary analysis. Out-of-task label counts the observations for which the reader's diagnosis belongs to another disease group; they are counted as no diagnostic evidence for the task. Overturned, out of scope counts the observations carrying this certainty label. No excerpt counts the patients for whom the pipeline retrieved no usable excerpt.

| Disease / bucket | n | Target disease | Other in-scope condition | No diagnostic evidence | Clear diagnosis | Out-of-task label | Overturned, out of scope | No excerpt |
| --- | ---: | ---: | ---: | ---: | ---: | ---: | ---: | ---: |
| ALS / MND · A (ICD-10) | 100 | 67 | 13 | 20 | 92 | 2 | 2 | 7 |
| ALS / MND · B (keywords only) | 100 | 6 | 1 | 93 | 91 | 25 | 2 | 17 |
| Multiple sclerosis · A (ICD-10) | 100 | 90 | 6 | 4 | 92 | 0 | 1 | 3 |
| Multiple sclerosis · B (keywords only) | 100 | 18 | 7 | 75 | 91 | 4 | 1 | 0 |
| Parkinson · A (ICD-10) | 100 | 88 | 3 | 9 | 92 | 0 | 0 | 7 |
| Parkinson · B (keywords only) | 100 | 24 | 1 | 75 | 93 | 9 | 3 | 0 |
| Huntington · A (ICD-10) | 100 | 92 | 0 | 8 | 97 | 2 | 0 | 7 |
| Huntington · B (keywords only) | 100 | 18 | 7 | 75 | 92 | 6 | 0 | 21 |
| **All** | **800** | **403** | **38** | **359** | **740** | **48** | **9** | **62** |

#### Supplementary Table S17. Distinct-patient selection flow and study-set overlap

Counts refer to the initial project extraction and disease-specific candidate selection, before LLM interpretation. These populations are distinct from the annotated validation observations. All counts below are distinct patients, not patient–disease memberships.

| Population | Full cohort | Study | Holdout |
| --- | --- | --- | --- |
| Initial project extraction | 162,095 | 129,676 | 32,419 |
| At least one target code or disease-group regex match | 143,900 | 115,072 | 28,828† |
| No target code and no disease-group regex match | 18,195† | 14,604 | 3,591† |
| At least one note among the 37 eligible types | 161,560 | 129,253 | 32,307† |
| No note among the 37 eligible types | 535† | 423† | 112† |

† Calculated by subtraction. The study set and the holdout partition the initial extraction; we counted the full cohort and the study set with the same regular expressions and the same 37 note types, and each holdout count marked † is the difference between the two. Note-availability rows describe the whole initial population and overlap the selection rows.

In the study set, 14,604 patients (11.26%) have neither a target code nor a regex match: 14,582 have an eligible note and 22 have none. The latter count is restricted to the unselected group. Across the entire study set, 423 patients have no eligible note; the remaining 401 are retained through a target code. No eligible note means no note in any of the 37 types, not that one particular type is absent. Neither note availability nor a regex match establishes diagnostic validity.

**Study-set code–regex overlap.** The four internal cells are calculated from the code, regex and union counts of the study set. Codes and regex matches are pooled across all four disease groups.

| Target ICD-10 code | Regex match | No regex match | Total |
| --- | --- | --- | --- |
| Present | 35,245 | 1,774 | 37,019 |
| Absent | 78,053 | 14,604 | 92,657 |
| Total | 113,298 | 16,378 | 129,676 |

The globally code-negative, regex-positive cell is not the sum of disease-specific B buckets: patients can match multiple groups and can be code-positive for one disease while belonging to another disease's B bucket. Patients with neither selection criterion are not clinically confirmed negative controls.

#### Supplementary Table S18. ICD-10 prefixes and exact eligible note types

The initial broad Cohort360 extraction was refined using a target ICD-10 code or a disease-specific regex match. Code matching uses prefixes in condition_source_value, without a diagnosis-position restriction. A patient with both code and textual evidence belongs to A; B requires textual evidence without a corresponding code for that disease.

| Disease group | ICD-10 prefix(es) |
| --- | --- |
| ALS / MND | G12 |
| Parkinson and related syndromes | G20, G21, G22 |
| Multiple sclerosis | G35 |
| Huntington | G10 |

The 37 values below are the note types considered for candidate selection and dossier preparation. A note is included if its note_class_source_value array contains any listed value; multiple matching types do not multiply the note. Values are the note-type codes of the warehouse, preserved verbatim; they include an unknown (INCONNU) and an unspecified (Non Renseigné) category. Source-population counts include short notes; subsequent dossier preparation applies its separate minimum-length and excerpt rules.

| No. | Exact note-type value |
| --- | --- |
| 1 | CRH |
| 2 | CRH-HOSPI |
| 3 | CR-HOSP |
| 4 | CRH HOSPI |

| No. | Exact note-type value |
|---:|:---|
| 5 | CRH-S |
| 6 | CR-CONS |
| 7 | CRCONS |
| 8 | LT-CONS |
| 9 | LT-ORD |
| 10 | CR-URGE |
| 11 | CRH-J |
| 12 | DOC-AUTRE |
| 13 | LT-ORDO |
| 14 | INCONNU |
| 15 | CR-IMAGE |
| 16 | SYNTH-EPISODE |
| 17 | CR-OPER-ACCOUCH |
| 18 | LT-AUTR |
| 19 | CRH-CHIR |
| 20 | CR-OPER |
| 21 | LT-CRT |
| 22 | CR-ACTE-DIAG-AUTRE |
| 23 | CRH-NEUROL |
| 24 | LT-SOR |
| 25 | BMI |
| 26 | CERTI |
| 27 | CRH-LT-SOR |
| 28 | CR-BILFONC |
| 29 | CRH-ORTHO |
| 30 | RCP |
| 31 | LT-CRH |
| 32 | LT-TYPE |
| 33 | DOC-EVOL |
| 34 | Non Renseigné |
| 35 | CR-ANAPATH |
| 36 | CRH-NEUROP |
| 37 | PPS |

Disease-specific selection combines the regex groups case-insensitively before clinical interpretation. The candidate filter does not resolve negation, family history or uncertainty. Its historical selection patterns and the downstream, iteratively refined NCOB excerpt matchers serve different steps; the latter are documented in Table S1.

### Supplementary Figure S1. Source-population flow

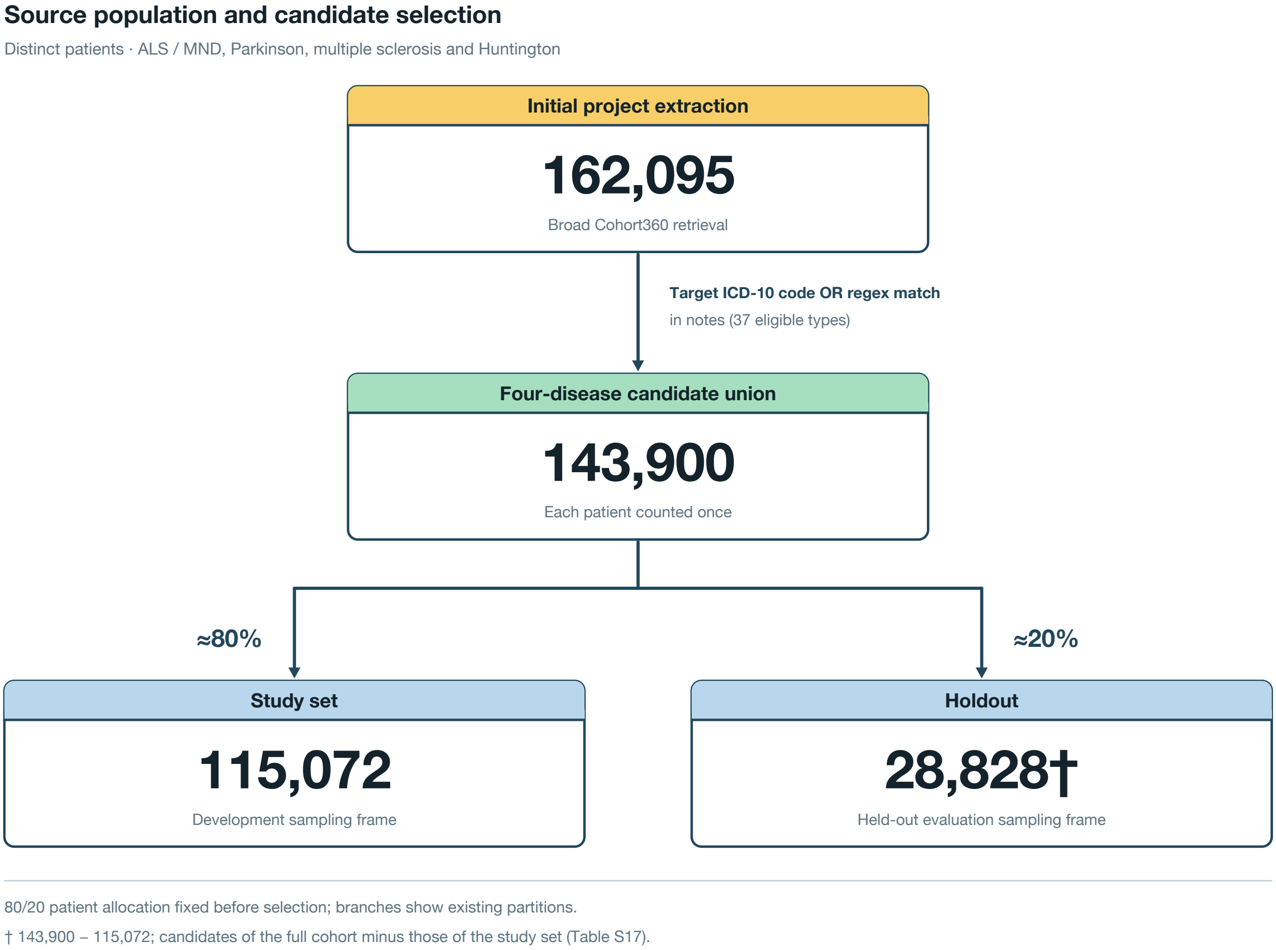


**Supplementary Figure S1. Source-population selection and existing study/holdout partitions.** The initial project extraction contains 162,095 distinct patients. Retaining a target ICD-10 code or a disease-specific regex match in any of the 37 eligible note types yields 143,900 distinct candidates across ALS/MND, Parkinson and related syndromes, multiple sclerosis and related conditions, and Huntington and other choreas. A target code is sufficient even without an eligible note. The branches contain 115,072 study candidates and 28,828 holdout candidates (approximately 80% and 20%). The global patient-level 80/20 split (seed 42; 129,676 study and 32,419 holdout patients) was fixed before disease-specific selection; the diagram displays those existing partitions, rather than a new split after filtering. † The distinct holdout candidate count is calculated as 143,900 − 115,072: the full cohort and the study set were counted with the same regular expressions and note types. These are sampling-frame counts, not counts of clinically confirmed cases or completed model evaluations. Selection details are in Supplementary Tables S17–S18.

#### Supplementary Table S19. Candidate-cohort retrieval expressions

Candidate selection and excerpt retrieval are separate operations. The candidate filter combines all detection expressions within each disease group, before applying any matcher-specific exclusions. Matching uses Spark SQL `RLIKE` on full note text, case-insensitively. Notes are restricted to the 37 types in Table S18; no minimum note length is required at this selection stage.

For each disease, bucket A contains patients with a corresponding ICD-10 prefix. Bucket B contains patients with at least one matching note and no corresponding disease code. The candidate cohort is the union of A and B across the four diseases; a patient can belong to several disease groups.

The 131 component expressions are regular expressions written to match French clinical text, with its abbreviations and spelling variants. The expressions are not reproduced in this supplement. We describe in English what they match: for each disease group, the first row gives the ICD-10 prefixes and the number of expressions, and the following rows divide these expressions by content.

| Disease group | ICD-10 prefixes | Component expressions | Mentions matched |
| --- | --- | --- | --- |
| **ALS / MND** | G12 | **29** | |
| | | 9 | Clinical forms: bulbar, spinal or respiratory form or onset; bulbar or spinal involvement; pseudobulbar syndrome |
| | | 7 | Disease names: amyotrophic lateral sclerosis, in full or by its French abbreviation; Charcot disease and the name Charcot alone; spinal amyotrophy; the abbreviation of Charcot–Marie–Tooth disease followed by the word for spinal |
| | | 4 | Drugs: riluzole (Rilutek) and edaravone (Radicava) |
| | | 9 | Other motor neuron diseases: generic phrases for a disease or an involvement of the motor neurons or of the anterior horn; motor neuronopathy; the abbreviation MND; primary lateral sclerosis; spinal muscular atrophy; multiple multineuropathy |
| **Parkinson** | G20, G21, G22 | **46** | |
| | | 9 | Atypical parkinsonian syndromes: Lewy bodies, multiple system atrophy, supranuclear palsy and corticobasal degeneration, in full or abbreviated |
| | | 5 | Disease names: Parkinson disease; idiopathic Parkinson disease, in full or abbreviated; the name Parkinson alone, with spelling variants |
| | | 14 | Drugs: levodopa (L-dopa), carbidopa and piribedil; the brand names Modopar, Sinemet, Stalevo, Akineton, Artane, Parkinane, Deprenyl, Sifrol and Neupro; the term for antiparkinsonian drugs |
| | | 6 | Parkinsonian syndromes: parkinsonian syndrome, parkinsonism and the adjective parkinsonian, with spelling variants, including drug-induced, iatrogenic, secondary, vascular or post-traumatic forms |
| | | 12 | Extrapyramidal signs: extrapyramidal syndrome, stiffness, rigidity or hypertonia; plastic rigidity; cogwheel sign; bradykinesia; akinesia; tremor of the extremities; akinetic-rigid syndrome |
| **Multiple sclerosis** | G35 | **42** | |
| | | 4 | Disease names: multiple sclerosis, in full with spelling variants or by its French abbreviation; the phrase for “secondary progressive” |
| | | 27 | Drugs: interferon beta (Avonex, Rebif, Betaferon, Plegridy), natalizumab (Tysabri), ocrelizumab (Ocrevus), ofatumumab (Kesimpta), alemtuzumab (Lemtrada), fingolimod (Gilenya), ozanimod (Zeposia), siponimod (Mayzent), dimethyl fumarate (Tecfidera), teriflunomide (Aubagio), cladribine (Mavenclad) and glatiramer (Copaxone) |
| | | 5 | First clinical event: clinically isolated syndrome, in full or abbreviated; first demyelinating event or episode; first relapse |
| | | 6 | Demyelinating conditions: demyelinating disease, pathology, abnormality or lesion; demyelinating episode or event; demyelination; myelitis |
| **Huntington** | G10 | **14** | |
| | | 10 | Disease names: Huntington disease, Huntington chorea and the name Huntington alone, with spelling variants; hereditary or degenerative chorea; choreic disease; chorea disease, with a spelling variant |
| | | 4 | Drugs: tetrabenazine (Xenazine) and deutetrabenazine (Austedo) |

The expression used for code–regex overlap and negative-cohort counts is the union of the 131 component expressions. The disease-specific code condition is combined with its own regex condition before taking the patient union; the code-prefix union is G10, G12, G20, G21, G22 and G35.

### Initial broad extraction

The initial search used six French terms: the names of multiple sclerosis and of amyotrophic lateral sclerosis, the abbreviations of these two names, “Parkinson” and “Huntington”. Broad token matching could retrieve each word of a name separately. We reproduced this behaviour using eight stem-based expressions, one for each word or abbreviation of the six terms, the preposition of the first name excepted. This reconstruction describes the broad extraction step; it is not the disease-specific candidate filter above.

**Supplementary Figure S2. ALS/MND adjudication prompt**

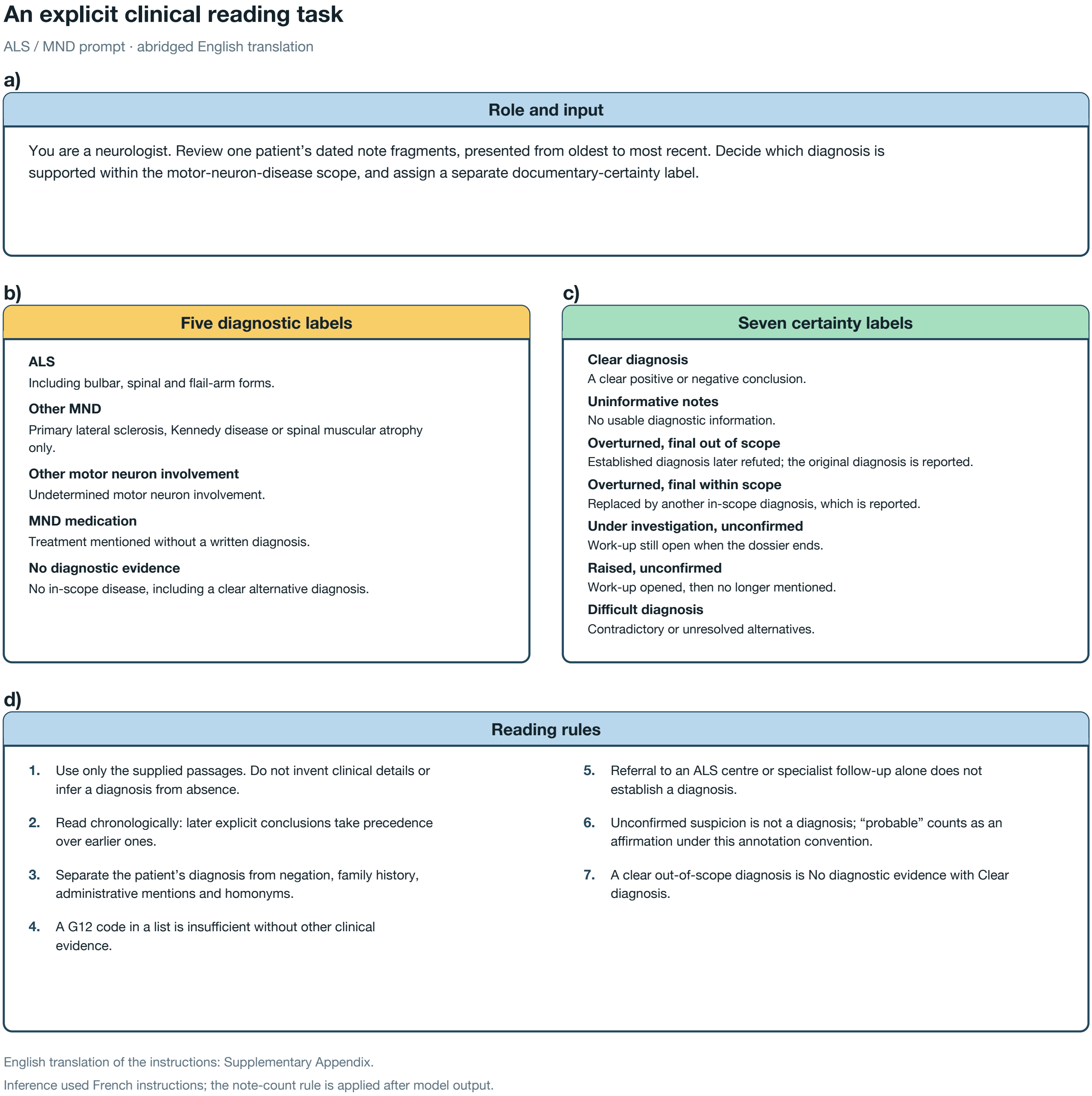


**Supplementary Figure S2. Structure of the ALS/MND adjudication prompt.** (a) Role and chronological input. (b–c) Five diagnostic labels and seven documentary-certainty labels. (d) Reading rules for longitudinal reconciliation, family history, administrative mentions and supporting evidence. Instructions and labels are translated and abridged for display; inference used the full French prompt, which ends with few-shot examples that are not shown. The English translation of the instructions is given in the Supplementary Appendix. The source-note-count rule is applied after model output.

### Supplementary Appendix. English translation of the ALS/MND adjudication prompt

The four adjudication prompts are written in French, the language of the clinical notes, and inference used the French text. The French prompts are not reproduced in this supplement. The text below is an English translation of the instructions of the ALS/MND prompt of the validation campaign, provided for readers; JSON field names and permitted labels are translated as well. It accompanies the abridged presentation in Supplementary Figure S2. The prompts of the three other diseases have the same six sections (role, scope, rules, output, reasoning and examples), with their own diagnostic labels and reading rules. To protect patient confidentiality, the few-shot examples that close each prompt are not reproduced: in the translation below, the marker *few-shot examples* stands in their place. They are short dossiers derived from clinical cases, each followed by the expected output: four for ALS/MND and five for each of the other three diseases. The same disease-specific prompt was used for both selection buckets and all model configurations. The note-count rule is applied after the model output; it is not inserted into the prompts.

<role>
You are a neurologist. You are given a patient's DOSSIER: dated clinical notes restricted to passages in which amyotrophic lateral sclerosis or a differential diagnosis was detected. The passages are FRAGMENTS, bounded by “…” and presented from OLDEST to MOST RECENT. Draw a conclusion about THIS patient: which diagnosis should be retained within the SCOPE defined below, and with what degree of certainty?
</role>

<scope>
This task covers the family of MOTOR NEURON DISEASES, centred on ALS but not limited to it.

For this task, the `diagnosis` field identifies the diagnostic category concerned and the `certainty` field describes its status in the dossier.

There are EXACTLY four permitted values for `diagnosis`, and no others:

- "ALS": amyotrophic lateral sclerosis, also known as Charcot disease, including its forms (bulbar, spinal, flail arm).

- "Other MND (PLS, Kennedy, SMA)": a NAMED motor neuron disease distinct from ALS. There are only THREE, and this class contains nothing else: primary lateral sclerosis (PLS), Kennedy disease (X-linked spinal and bulbar muscular atrophy), and spinal muscular atrophy (SMA, all types).

- Other motor neuron involvement: undetermined motor neuron involvement. Note: involvement of both the upper and the lower motor neuron is ALS.

- "Motor-neuron-disease medication": the dossier documents only a treatment from this disease family (riluzole, Rilutek), without any written diagnosis.

- "No diagnostic evidence": EVERYTHING ELSE. This answer means “the dossier describes no motor neuron disease”, NOT “I found nothing”.
    * A diagnosis of any other disease, including a neurodegenerative one (for example Parkinson disease), is labelled "No diagnostic evidence" here.
    * In particular, the differential diagnoses brought up by retrieval are labelled "No diagnostic evidence": CMT / Charcot–Marie–Tooth disease, CIDP, Lewis–Sumner syndrome, multifocal motor neuropathy with conduction block (MMNCB), motor neuropathy, cervical spondylotic myelopathy and gangliosidosis.

There are EXACTLY seven permitted values for `certainty`, and no others:

- "Clear diagnosis": the dossier reaches a conclusion, one way or the other. A dossier that clearly establishes another disease or no diagnosis is CLEAR. Patient dossiers may mistakenly alternate between Charcot–Marie–Tooth disease and Charcot disease. If the disease is indeed CMT, the answer is "No diagnostic evidence", "Clear diagnosis".

- "Uninformative notes": the passages contain no usable diagnostic information (headings, administrative mentions, incidental mentions).

- "Diagnosis overturned, final out of scope":
    * a **clearly established** diagnostic position is explicitly reversed over the course of the dossier: a diagnosis is asserted and then refuted, and the final diagnosis lies outside the scope of ALS and motor neuron diseases.
    * in this case you must assign the original diagnosis (e.g. "ALS") with the certainty "Diagnosis overturned, final out of scope". Explain in the rationale that the historical diagnosis is no longer retained at the end of the dossier.

- "Diagnosis overturned, final within scope":
    * a **clearly established** diagnostic position is explicitly reversed over the course of the dossier: a diagnosis is asserted and then refuted, and the final diagnosis lies within the scope of ALS and motor neuron diseases. For example, PLS that becomes ALS.
    * in this case you must assign the final diagnosis (e.g. "ALS") with the certainty "Diagnosis overturned, final within scope". A hypothesis that is merely raised and then ruled out is not sufficient to constitute a reversal.

- "Raised, unconfirmed": an explicit diagnostic work-up is opened and is no longer mentioned in the rest of the patient's dossier before a clear diagnosis has been made.
- "Under investigation, unconfirmed": the investigation is open and the dossier ends before any conclusion.
- "Difficult diagnosis": the dossier is contradictory, or differential diagnoses coexist without being resolved.

</scope>

<rules>

1. Base your conclusion ONLY on the supplied passages. Do not invent clinical information or infer anything from an absence.
2. The dossier is CHRONOLOGICAL. Read it as a trajectory: what the MOST RECENT notes say takes precedence over what older notes said, and a diagnosis explicitly ruled out later no longer stands.
3. Negation (“no evidence for…”), FAMILY history (“father followed for…”), administrative mentions (department or building names, e.g. “Île-de-France ALS Rare Disease Centre”, “Charcot Building”, or a list of codes), and homonyms are not diagnoses of the patient.
4. A G12-family code appearing in a LIST of codes — “Associated diagnoses: J9600, Z515, G12.2, I10”, “Principal diagnosis: G12.2 / associated diagnoses: E440, N390” — is NOT a diagnosis by itself. OTHER evidence is required elsewhere in the dossier. The code CORROBORATES clinical evidence; it never replaces it.
5. Follow-up, a consultation, an appointment, an address or a referral to a specialist centre such as an “ALS multidisciplinary clinic” is NEVER, BY ITSELF, diagnostic evidence. The centre CORROBORATES clinical evidence; it never replaces it.
6. A suspicion or a hypothesis that is never confirmed is not a diagnosis. In this neurological context, however, “probable” or “probably” counts as an affirmation.
7. A dossier that plainly establishes an out-of-scope disease or no disease is a CLEAR “No diagnostic evidence”, not a difficult case.

</rules>

<output>

Reply only with a JSON object carrying, IN THIS ORDER, the fields `rationale`, `diagnosis`, `certainty`:

- `rationale`: your analysis of the dossier, BEFORE concluding.
- `diagnosis`, exactly one of these values:
    · No diagnostic evidence
    · ALS
    · Other MND (PLS, Kennedy, SMA)
    · Other motor neuron involvement
    · Motor-neuron-disease medication
- `certainty`, exactly one of these values:
    · Clear diagnosis
    · Uninformative notes
    · Diagnosis overturned, final out of scope
    · Diagnosis overturned, final within scope
    · Under investigation, unconfirmed
    · Raised, unconfirmed
    · Difficult diagnosis

</output>

<reasoning>

In no more than three sentences, and in this order: what the most recent notes state; what elsewhere in the dossier contradicts or qualifies them; and the reasoning that leads you to your conclusion for the `diagnosis` and `certainty` fields.

</reasoning>

<examples>

*few-shot examples*

</examples>
